# Prospective evaluation of outbreak forecasting with large language models during the 2026 Bundibugyo epidemic

**DOI:** 10.64898/2026.12.22.26371140

**Authors:** Nina Schmid, Kilian Volmer, Sam Abbott, Sebastian Funk, Jan Hasenauer

## Abstract

Timely forecasts of cases and deaths can support public health decision-making. Widely used mathematical models base forecast mostly on structured surveillance data and struggle to incorporate news and situation reports. General purpose, agentic reasoning models based on Large Language Models (LLMs) can draw on these sources, but their value for real-time forecasting remains unclear and difficult to establish retrospectively. Here, we propose a workflow for prospectively evaluating agentic outbreak forecasting and illustrate its use during the 2026 Bundibugyo virus disease outbreak. To meet key evaluation requirements like documented evidence and tool access, the workflow separates evidence collection from forecast generation and varies data availability, tool access, and task organization. Configurations given counts and official situation-report summaries achieved the best forecast scores in six out of eight evaluation categories, suggesting that official situation reports can add useful context to agentic forecasts. However, our analysis shows that the forecast accuracy declined with longer forecasting horizon, with persistence baselines remaining a competitive benchmark with only three out of 13 forecasting configurations exhibiting lower average WIS for one week ahead case forecasts.

## Introduction

Over the past several decades, epidemiological modelling has been based on mathematical models. Often, compartmental models in the tradition of Kermack and McKendrick^1^ are used. While this approach has proven very useful, these models require structured surveillance data. Contextual information from news coverage or situation reports can be difficult to incorporate. This limitation may contribute to reduced forecast accuracy when such information is relevant to epidemic dynamics. For example, during the 2013-2016 Ebola Virus Disease outbreak in West Africa, many models were published to estimate key parameters of the epidemic such as the reproduction number or to forecast case numbers^2^. Most models published during this outbreak used only aggregated case data published by the World Health Organization (WHO)^2^. Few explicitly incorporated additional data on social mobilization efforts or media reports^2^. However, early critiques noted that models overestimated case numbers^3^ or gave insufficient attention to their underlying assumptions^4^. A review concluded that early forecasting is difficult and that forecasts more than a few weeks ahead should be interpreted as scenario evaluations^5^. As more data become available, more complex and flexible models should be used^5^.

At the same time, there is evidence that ensembles of human-generated forecasts from experts and lay people are often competitive with or better than model-based predictions. This has been investigated across varying forecasting tasks and for a broad range of diseases like SARS-CoV-2^6–11^, Mpox^12,13^, flu^14^, Chikungunya^14^ or Ebola^15^. It has been hypothesized that the quality of human forecasts reflects, in part, the ability of forecasters to use the contextual information that is – as mentioned above – difficult to incorporate into mechanistic models^8,14^. However, human-generated forecasts are constrained by experts’ limited time, especially during outbreak situations^7^, early participant dropout, with a median of one submission per participant in some studies^8,10^, and mental capacities limiting the number of targets^9^.

General-purpose reasoning models, such as large language models (LLMs), could help address these limitations. They can process textual information, search for news and situation reports, and generate forecasts repeatedly. LLM-based workflows have lately gained much attention in epidemiology. They have been used to generate simulation code using existing software^16^ and to build simulations from scratch^17,18^. They have generated health reports^19^, constructed mobility matrices^20^, specified behaviour for agent-based simulations^21^, assisted in evaluating policies^22^ and extracted parameters from the literature^23^. Questions remain about whether LLMs can capture epidemic dynamics ^22^ and how well they forecast during an ongoing outbreak.

Here, we define requirements for prospectively evaluating agentic forecasts based on LLMs and describe an agentic workflow that implements them. The workflow separates evidence collection from forecast generation, allowing us to vary data availability, tool access, and task organization. We illustrate its use with a case study of the 2026 Bundibugyo virus disease outbreak, comparing forecasts of reported cases and deaths across configurations and against statistical baselines. We also analyse the agents’ forecast explanations to examine which sources and methods they report using and how these choices are associated with forecast performance.

## Results

### Requirements for prospectively evaluating agentic outbreak forecasting

Our aim was to assess the forecasting performance of agentic systems (based on LLMs)^24^ for infectious disease outbreaks when they have access to different types of outbreak evidence, including reported case and death counts, situation reports, and news coverage. This poses several challenges. (i) The available evidence changes as an outbreak unfolds. In a retrospective evaluation, the forecast outcomes may already be present in the training data used for the agents or accessible through web searches. (ii) Agents may interpret an underspecified task differently, for example by choosing different forecast dates or definitions of the target. (iii) Submitted forecasts alone may provide little insight into which sources, assumptions, and methods the agents used.

To ensure a robust evaluation, we started by defining the evaluation requirements. To this end, we reviewed how the European and US COVID-19 Forecast Hubs collected and assessed prospective forecasts, as well as the EPIFORGE 2020 guidelines for reporting epidemic forecasting studies^25^. The hubs provided examples of standardized targets, horizons, and submission formats, as well as approaches for comparing probabilistic forecasts against common observations and baselines^26^. EPIFORGE informed how we documented input data (Items 5 – 7), methods (Items 8, 9), and evaluation procedures (Items 10 – 14). This yielded five requirements.

1. **Prospective forecast submission.** Issue and timestamp forecasts while the outbreak is unfolding and before the target observations become available. Record the issuance date and the information cutoff for each forecast.
2. **Explicit forecasting tasks.** Specify the target quantity, geographical scope, forecast horizon, representation of uncertainty, and output format (see EPIFORGE Item 2). For assignments covering several targets, state which outputs must be consistent with one another.
3. **Documented evidence and tool access.** Record which data and contextual sources each agent receives and which tools it can use (see EPIFORGE Items 5, 7). Hold the forecast targets fixed when comparing configurations that differ in evidence or tool access.
4. **Independently verifiable records.** Preserve timestamped submissions on a platform that permits independent verification (see EPIFORGE Item 16). Link each submission to its inputs, prompt, model version, and available execution records. Retain the agent’s explanation of the sources, methods, and assumptions used.
5. **Comparable forecast evaluation.** Score agent and baseline forecasts against the same observations for matching targets and intervals (see EPIFORGE Item 10). Document deviations from the assigned targets, missing forecasts, and failed runs.

To meet these requirements, we developed a workflow that separates evidence collection from forecast generation.

### A workflow for agentic outbreak forecasting

To meet the five evaluation requirements, we developed an automated workflow for agentic outbreak forecasting that separates evidence collection from forecast generation. Its main components are numerical data collection, contextual evidence summarization, forecast generation and documentation, and an orchestration layer that schedules these steps. The configuration specifies the forecast targets, the evidence available to each agent, and the actions it may perform.

#### Prospective forecast submission

The orchestration layer of the workflow schedules evidence preparation and forecast generation as the outbreak unfolds. Dependent tasks start once their required inputs are available. The workflow distinguishes the forecast issuance date, the information cutoff, and the future target dates. It also specifies what information is retained between runs. Forecasts can be generated independently at each issuance or informed by previous explanations, predictions, and subsequently observed outcomes. When this context is available, agents are asked to document in their reasoning files how it informed the new forecast.

#### Explicit forecasting tasks

Each agent receives a prompt defining the scope and deliverables (targets) of its assignment. For forecasting agents, the prompt specifies the target quantities, geographical scope, forecast horizon, representation of uncertainty, output format, and consistency requirements. Targets can be assigned separately or combined into one task. In the combined setting, consistency across predictions is an explicit requirement. Researchers thereby define what constitutes a valid deliverable, while agents can choose methods, select evidence, and make assumptions within the scope of the assignment.

#### Documented evidence and tool access

The workflow retrieves structured numerical data, such as reported case and death counts published by health agencies or NGOs using deterministic code without the involvement of agents. Contextual information from situation reports, news coverage, and public social-media posts may be presented as numbers, text, or figures. Dedicated summary agents extract this information and retain source references, dates, and relevant qualifiers to distinguish explicitly reported information from uncertain evidence. Forecasting agents assess the relevance of available sources to the assigned task by writing reasoning files summarising sources. All agents document assumptions, or calculations used for the forecasts. The configuration specifies whether agents are restricted to the supplied material or can retrieve additional sources and write and execute code. Separating evidence preparation from forecasting allows the same prepared evidence to be reused across configurations and the same forecasting task to be run with different inputs or tools. It also makes it possible to trace information from the original source through the extracted evidence to the assumptions used in a forecast.

#### Independently verifiable records

Timestamped forecast submissions are retained in version-controlled repositories on GitHub, together with the corresponding inputs, prompts, model versions, and outputs. Each forecast is accompanied by a human-readable reasoning file describing the evidence used, the methods, key assumptions, how uncertainty was quantified, and supporting calculations or code. Where available, session transcripts are also retained and provide a more detailed execution record. Together, these materials support verification of submission timing and reconstruction of individual runs.

#### Comparable forecast evaluation

The recorded targets, anchor dates, and forecast intervals allow forecasts of one workflow configuration to be matched to the corresponding observations, baseline forecasts, and forecasts produced with different configurations. The workflow provides a score-based evaluation of predictions and prediction intervals, and documents deviations, missing forecasts, and failed runs.

### Prospective application to the Bundibugyo virus disease outbreak

To illustrate the workflow and prospective evaluation of agentic forecasts based on frontier LLMs, we applied it to the 2026 Bundibugyo virus disease outbreak centered in the Democratic Republic of the Congo (DRC) ^27^. The overall setup is illustrated in Figure 1.

**Figure 1:**
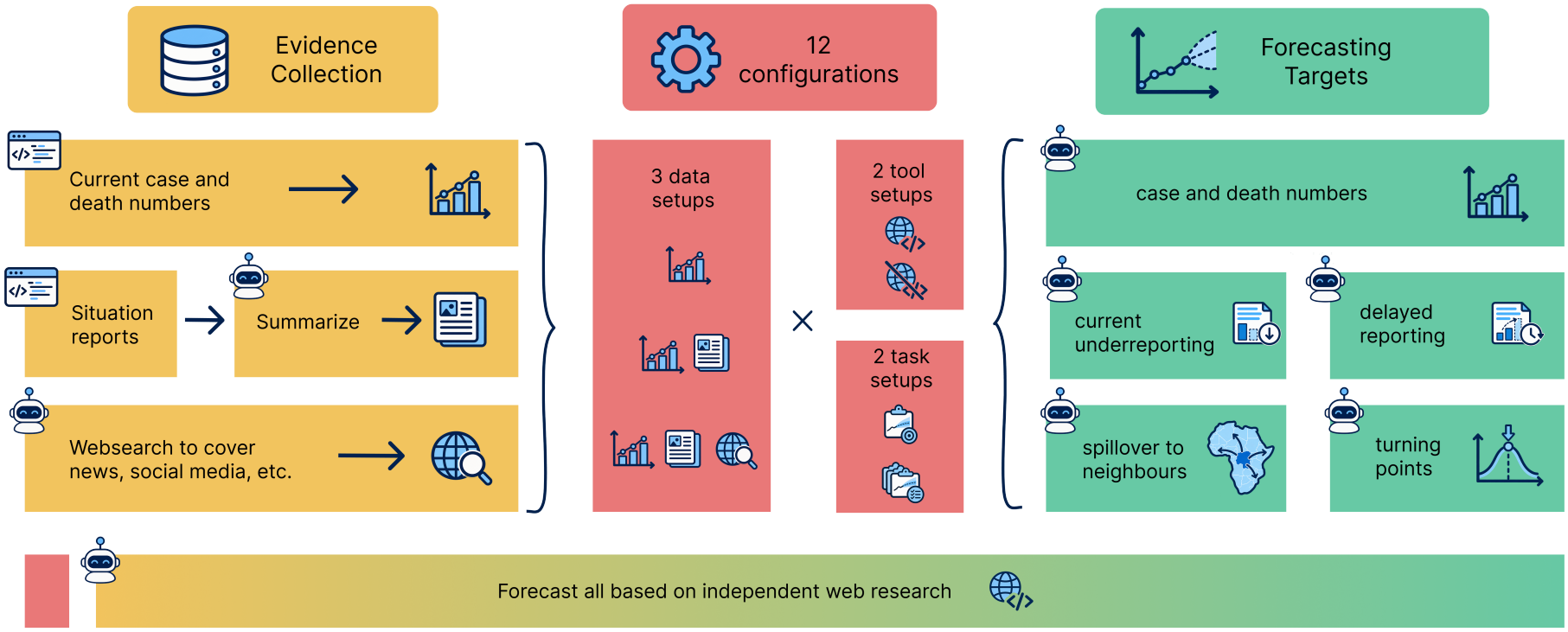
Experimental design for agentic forecasting during the 2026 Bundibugyo virus disease outbreak. The left column (yellow) shows how the inputs were prepared. Script icons denote automated data retrieval, and robot icons denote LLM agents. The centre column (red) shows how the 12 structured configurations were formed by crossing three nested sets of inputs (counts alone, counts together with report summaries, and both with additional web findings) with two tool setups (with or without web search and code execution) and two task setups (individual or combined targets). The right column (green) shows the original targets. The quantitative evaluation focuses on reported case and death counts. The bottom row shows the 13th configuration, in which a single agent gathered its own evidence online and addressed all targets in one assignment.

The World Health Organization (WHO) reports national case and death counts for all affected countries for Sundays. In the structured settings, we therefore issued weekly forecasts on Tuesdays for the following four Sundays, allowing time for the publication of the situation reports. The forecasting targets encompassed first of all reported case and death counts, on which the quantitative forecast evaluation in this manuscript focuses. Further targets included changes in epidemic dynamics, cross-border spread, current underreporting, and delayed reporting. We make all produced output available (see “Implementation and Availability” section).

We assessed how forecasting performance depends on three factors: Data availability, tool usage, and task definition.

First, to examine the impact of data availability, specifically the contribution of contextual information, on forecast performance, we considered three setups. (i) The **Counts setup** provided numerical case and death series assembled from official surveillance reports and an externally curated outbreak dataset^28^. (ii) The **Counts + Report Summaries setup** additionally supplied structured summaries of reports from the Institut National de Santé Publique (INSP) of the DRC, the WHO, and the Africa Centers for Disease Control and Prevention (Africa CDC), covering pharmaceutical and non-pharmaceutical interventions, geographical spread and contextual developments. (iii) The **All-data setup** further included information gathered by web-research agents, including news and public social-media sources concerning intervention acceptance, effectiveness, and other relevant conditions. Daily data summary agents record source provenance and updated existing findings as new information became available. Each structured forecasting setup received only its assigned input data and had no access to the data or results of other setups.

Second, to assess how tool access and code-based computation jointly related to forecast performance, we considered two forecast setups for each input setups. In the **Restricted setup**, agents could only read the supplied material and write output. In the **Tool Enabled setup**, they could additionally search the web for supplementary context and execute local code. The supplied task definitions required these agents to generate forecast values through saved computational code. The provided evidence remained the main source of information about the outbreak, while web-retrieval could supplement contextual and methodological information.

Third, to evaluate how task definition and organization influence forecast performance, we compared two different task setups. In the **Isolated Task setup**, predefined agents addressed each of the forecasting targets individually. In the **Combined Task setup**, one assignment covered all targets and required the agent to reconcile the outputs.

For the case and death forecasts evaluated here, combining three input setups with two tool-use setups and two task setups yielded 12 structured experimental configurations. In a 13th **Do-it-all** configuration, the agent received only the forecasting targets and output requirements and was responsible for collecting evidence and organizing its work (Fig. 1).

In the structured configurations, the prompts instructed agents to collect the permitted evidence, establish the temporal and geographical scope, generate the requested forecasts, and check them for consistency. The temporal scope distinguished the issuance date, the forecast anchor defined by the cutoff of the observed count series, and the future target dates. For time series forecasts, the first predicted increment covered the interval from the anchor to the first target Sunday. Subsequent increments then each covered the seven days until the next Sunday. This definition handled irregular reporting dates without treating every first-horizon prediction as the same seven-day forecast. The prompts requested predictive medians and central prediction intervals at coverage levels from 10% to 90% in 10% increments. For case and death counts, the prompt required both new and cumulative case numbers. Those were required to arise from a joint description of future increments and cumulative totals, while the marginal quantiles can not be added across horizons. Agents were instructed to check these requirements and the generated CSV structure before completing their tasks.

Each forecasting assignment also requested an explanation file linking the numerical outputs to sources, assumptions and calculations. For count forecasts, this included the forecast anchor, handling of recent growth and reporting artifacts, assumptions about dependence between horizons, and the approach to uncertainty quantification. *Tool Enabled* agents additionally referenced their saved code. Combined-task agents documented how they reconciled forecasts across targets. Together with available session transcripts these files allow for subsequent analysis of cited sources and employed methods. The prompts can be found in the dataset accompanying this manuscript with one example prompt reprinted in Supplementary Note S1.

The forecasting prompts also allowed comparison with previous forecasts. Agents were instructed to consult earlier explanations and compare their previous forecasts with new outcomes and newly available evidence. This information served as context for the new forecast. Agents were asked to state the usage of this context in their reasoning files.

We ran the forecasting pipeline weekly starting the week of July 27, 2026, using Claude Opus 5^29^ and through OpenAI’s Codex CLI (version [0.155.1])^30^, which calls a set of OpenAI models that changed over the study period (see Methods). While using the same overall workflow, the implementation details were different between both tools due to different interfaces (see Methods). On September 28, we revised the prompts in response to refusals (see next subsection), removed references to the case fatality rate from the death forecasting instructions, and requested additional prediction intervals (see Methods section for prompts and prompt updates). For comparability across rounds, we evaluated the predictive median and central 50% and 90% prediction intervals throughout. After October 6, we discontinued the isolated tasks for cross-border spread and changes in the epidemic curve. The combined tasks as well as the *Do-it-all* configuration retained all original targets.

### Task failures limited the availability of agentic forecasts

Before evaluating forecast performance, we assessed whether the workflow reliably produced forecasts across settings, tasks, and weekly rounds. We used the run records from Codex and Claude to identify missing forecasts, the causes and to update the agentic workflow. Two recurring problems limited forecast availability: Usage limits and biological-risk flagging.

In Codex, usage limits caused some task runs to time out. Most importantly, beginning November 24, a new five-hour usage limit prevented us from running all *Tool Enabled* tasks of a forecast round in parallel. We therefore discontinued Codex forecasting after the November 17 round. In Claude, usage limits prevented us from running all tasks at the same time. Instead, we called the *Restricted* tasks 5h after the *Tool Enabled* tasks finished, starting from August 7, 2026, to run them in a new usage limit session.

Biological risk flagging was a potential problem for both Codex and Claude, yet, – although the same prompts were used, the issue occurred almost exclusively for Codex. Biological risk flagging occurred less frequently with less capable models, hence, after forecasts failed due to biological risk flagging, we incorporated fallback chains: After trying with one model, we downgraded the model (if possible) to still obtain some results. The prompts, model configuration, and set of forecasting tasks changed during the study as we attempted to resolve emerging problems (Fig. 2a). Given these overlapping changes, variability across runs, and possible changes to the platform’s risk screening, we could not attribute differences between rounds to any individual change. Across the 17 Codex rounds through November 17, 189 of 544 task runs (34.7%) were flagged for biological risk at least once, and 46 of 544 (8.5%) did not produce a forecast after being flagged. The proportion of runs lost to flagging was highest on August 18, at 37.8% (Fig. 2b).

**Figure 2:**
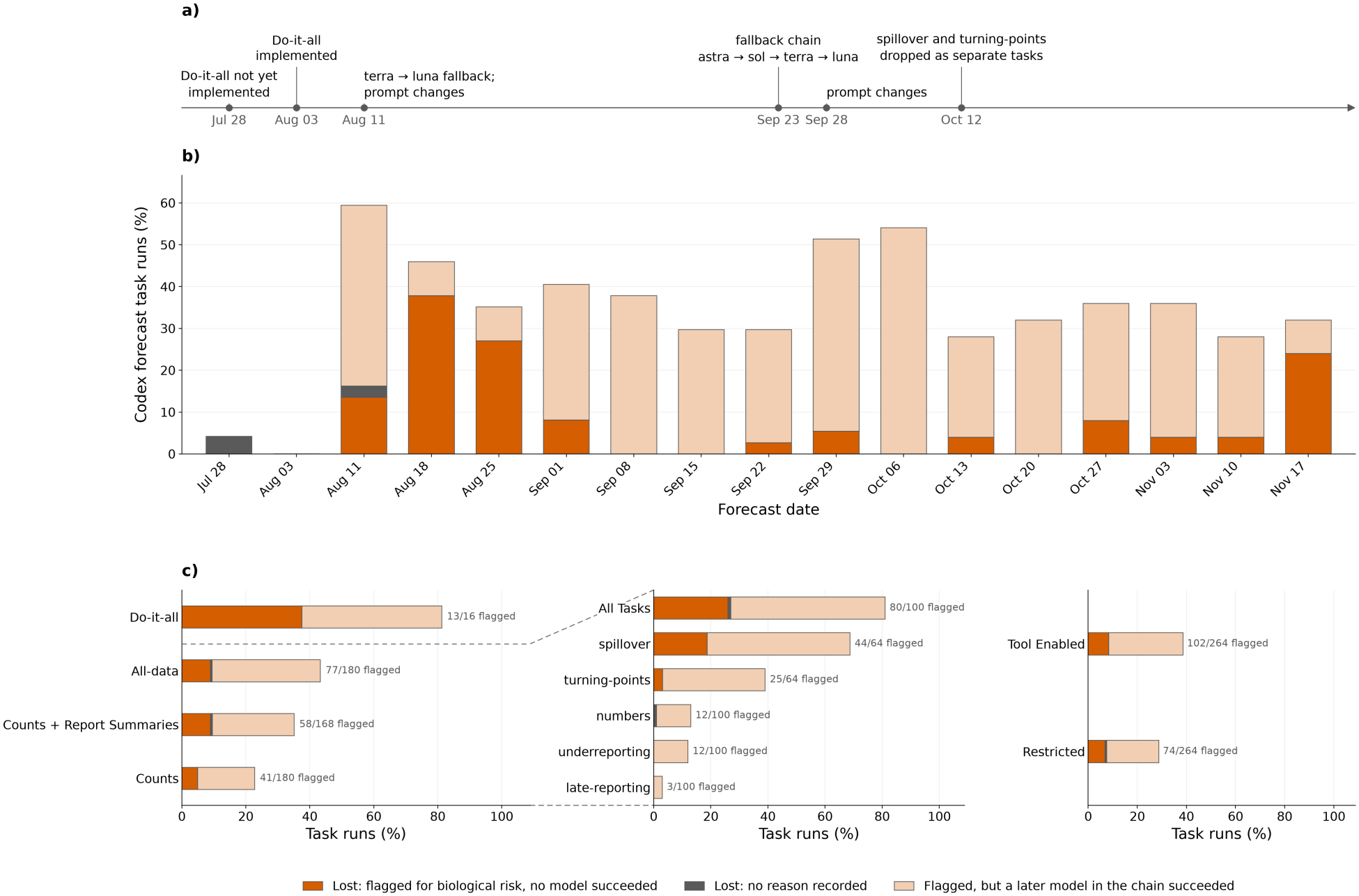
Biological-risk flags and missing forecasts in Codex. (a) Timeline of changes to the prompts, model configuration, and tasks. (b) Percentage of task runs affected in each forecast round. (c) Breakdown by data setting (left), task (middle), and tool setting (right). The dashed bracket identifies the three structured data configurations included in the task and tool breakdowns. Bar labels give the number of flagged runs out of the total in each group.

Flagging rates varied across data, task, and tool setups (Fig. 2c). Among the structured data setups, 22.8% of runs were flagged in the *Counts* setup, 34.5% in *Counts + Report Summaries*, and 42.8% in *All-data*. In the separate *Do-it-all* configuration, 13 of 16 runs were flagged and six (37.5%) did not produce a forecast. Among the structured tasks, flagging was most frequent for the *Combined Task* setup (80.0%), while the *Isolated Task* setup showed less flags with spillover (68.8%), followed by turning points (39.1%), case and death counts and underreporting (12.0% each), and delayed reporting (3.0%). The combined, spillover, and turning-point tasks accounted for all 40 losses due to refusals in the structured settings. *Tool Enabled* runs were flagged more often than *Restricted* runs (38.6% versus 28.0%, with 264 runs in each group).

In summary, the Codex forecast series was incomplete, and the forecasts that were produced came from a changing set of four models. Across the Claude runs, only one spillover forecast was lost due to biological risk flagging. We therefore focus the subsequent performance analyses on the more complete Claude forecast series. The Supplementary Figures S1 to S8 show the case and death forecasts alongside the observations at all four horizons.

### Forecast performance across input-data and task settings

Given the previous results, we asked how the accuracy and calibration of Claude-based agentic forecasts of reported cases and deaths varied across forecasting settings and horizons. To assess this, we scored forecasts of newly reported cases and deaths within each target interval using the weighted interval score (WIS)^31^, computed from the predictive median and the central 50% and 90% prediction intervals. In the structured settings, horizons +1 to +4 denote the first four Sundays on or after the forecast date. The +1 interval extends from the agent’s declared anchor date to the first target Sunday, and subsequent intervals run between consecutive target Sundays. Thus, the first interval varies in length between seven and nine days, whereas the later intervals span seven days. The *Do-it-all* agent instead placed its four targets 7, 14, 21 and 28 days after its own anchor date (see below). We averaged valid WIS values over the available forecast dates separately for each exact configuration, outcome and horizon.

On the count scale, WIS values ranged from 44.1 to 102.0 for case forecasts and from 24.9 to 54.2 for death forecasts. Our analysis showed that accuracy declined overall with forecast horizon for both outcomes; for example, for cases, the maximum WIS at the first horizon, 55.2, was lower than the minimum WIS at the fourth horizon, 70.5 (Figure 3). Performance of the death forecasts degraded slightly less, with an average WIS increase of 55.6% between the first and last horizons, compared with an average increase of 60.3% for the case forecasts. A configuration in the *Counts + Report Summaries* group achieved the lowest mean WIS in 6 of the 8 outcome–horizon comparisons. The other two comparisons favoured configurations in the *Counts* group. Neither *All-data* nor *Do-it-all* was best at any horizon. Across all horizons, the *Tool enabled* setup had a 2.5% higher WIS than the *Tool restricted* setup for case forecasts, but a 2.0% lower WIS for death forecasts. The *Isolated task* setup outperformed the *Combined tasks* setup for both case and death forecasts, with 1.3% and 2.0% lower WIS, respectively. Each mean was based on 17 to 19 forecasts.

**Figure 3:**
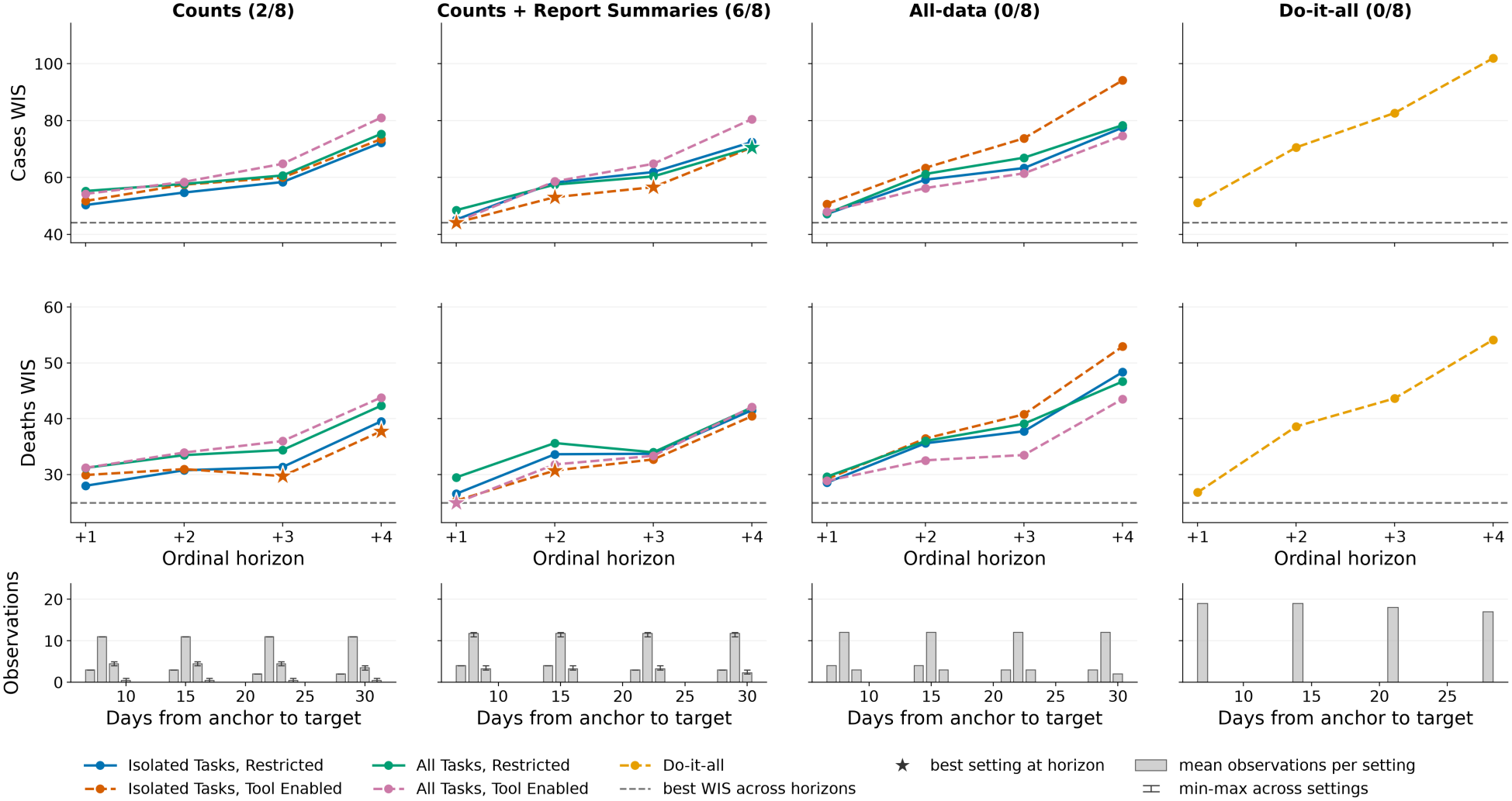
Weighted interval score (WIS) across input-data and task settings for case forecasts (top row) and death forecasts (middle row) at ordinal horizons +1 to +4. Lower WIS indicates better performance. Stars identify all configurations tied for the lowest mean WIS at each outcome and horizon. The value in each column heading reports the number of the eight outcome–horizon comparisons in which that data family contains at least one best-performing setting. The bottom row shows the mean number of valid WIS observations per setting by days from anchor to target; whiskers show the minimum–maximum range across settings.

The prediction intervals were mostly too wide, meaning that the observed counts fell within the intervals more often than expected at their nominal coverage levels (Supp. Figures S9 and S10). A configuration in the *Counts* and *All-data* groups came closest to nominal coverage, providing the best-calibrated setting in 5 and 6 of the 8 outcome–horizon comparisons at the 50% level, and 7 and 6, respectively at the 90% level. It was followed by *Counts + Report Summaries* (5 and 3 of 8). *Do-it-all* never had the best 50% coverage and had the best 90% coverage in 3 of 8 comparisons. Ties counted towards each group represented. The only configuration with systematically too narrow intervals at the 50% level was *All-data* with *All Tasks, Tool Enabled*. Thus, *Counts + Report Summaries* ranked first most often on WIS, while *Counts* and *All-data* ranked first most often on interval calibration.

All configurations contributed the same number of evaluable forecasts at each ordinal horizon: 19, 19, 18 and 17 at +1 to +4 (Figure 3, bottom row). These come from 19 weekly forecast rounds between July 28 and December 1. The later targets of the most recent rounds lay beyond the end of the observed series, so fewer forecasts are evaluable at longer horizons. For all settings except *Do-it-all*, the anchor date was the last date with available count data, two to five days before the Tuesday forecast date, so the +1 interval spanned 7 to 10 days. The observation panel stratifies forecasts by exact anchor-to-target duration. Because reporting cadence varied, and because on four of the 19 forecast dates the agents of different settings declared different anchor dates, otherwise identical forecast counts were spread over adjacent duration bins. The *Do-it-all* panel looks regular because its agent placed its targets 7, 14, 21 and 28 days after its own anchor. Until October 20, it anchored on the Sunday before the forecast date, so its targets coincided with the Sundays used by the other settings. From October 27 to November 17, it anchored on the preceding Saturday or, once, on a Friday, so its targets in these four rounds fell one or two days earlier. Moreover, its +1 interval always spanned 7 rather than 7 to 10 days, which may favour it at +1 on the count scale.

To assess whether the findings are sensitive to the choice of the scale ^32^, we compared WIS calculated on the original count scale (Figure 3) with WIS calculated after applying *x* ↦ ln(*x*+1) to the observed counts and forecast quantiles for cases and deaths (Supp. Figure S11). Key results were consistent. *Counts + Report Summaries* again achieved the lowest mean WIS most often, in 6 of 8 comparisons, covering cases at +1 to +3 and deaths at +1, +2 and +4. *Do-it-all* had the highest WIS at every outcome and horizon except deaths at +1. Overall, *Counts* and *All-data* each ranked first in one of the eight log-scale comparisons. In this evaluation, however, death forecasts scored slightly worse than case forecasts (mean WIS 0.130 vs. 0.122).

To assess variability across runs with the same inputs, we repeated the *Counts, Restricted, Isolated Task* forecast of September 8 four times, giving five runs in total, in a small experiment independent of the main workflow. The forecasts varied little across these repetitions (Supp. Figure S12).

In a second small experiment, we repeated the *Do-it-all* setting with the same prompt using two newer models, Claude Opus 5.5 and Claude Fable 5.1. Both agents started from the state of the original *Do-it-all* experiment after its first nine forecast rounds (July 28 to September 22), including its forecasts and reasoning. They then produced weekly forecasts from September 30 to December 2 (ten rounds) in parallel with the original agent (Supp. Figure S13). All three models produced very similar results for both cases and death forecasts. Yet, Fable 5.1 had on average smaller WIS values for horizons +3–+4 than the Opus models.

Overall, forecast accuracy declined with horizon for both cases and deaths. Configurations given *Counts + Report Summaries* achieved the lowest mean WIS in most outcome–horizon comparisons. Prediction intervals were mostly too wide. At the 50% level, *All-data* was best calibrated most often (6 of 8 comparisons), while at the 90% level, *Counts* was best calibrated most often (7 of 8). Ties counted towards each group represented. Thus, the rankings by WIS and interval calibration differed.

### Agentic forecasts do not consistently outperform baseline models

To evaluate the agentic forecasts, we compared the first-horizon forecasts with several baselines. First, we chose a persistence baseline^33^. For each forecast interval, the baseline simulates random walks centered on the most recent increase in reported counts over an interval of the same length. The steps are sampled from historical changes in these same-length totals, scaled to account for the time between observations.

Overall, the average forecast WIS across all structured configurations (i.e. without the *Do-it-all* configuration) was 48.9 for case forecasts and 28.6, in comparison to a persistence baseline WIS of 47.1 and 28.7 for cases respectively deaths. Comparing the mean WIS per forecast for each configuration with the average WIS of the persistence baseline, only three configurations were better for the case numbers and only five for the death counts. For case forecasts, these are all configurations from the *Counts + Report Summaries* group that already showed the best results at the +1 horizon across all data setups (3). Specifically, those were *Counts + Report Summaries, Tool Enabled, Isolated Task*, *Counts + Report Summaries, Tool Enabled, Combined Task*, and *Counts + Report Summaries, Tool Restricted, Isolated Task*. For death forecasts, in addition to these three, also the *Counts, Isolated Task, Tool restricted* and the *All-data, Tool Restricted, Isolated Task* setting had better average WIS.

To investigate the influence of the baseline choice, we also used two different INARCH baselines. They treat each daily count either as Poisson or as negative binomial with a mean that is a linear function of the previous *p* daily counts. *p* is fitted on data outside of this study period, while all other parameters are refitted by maximum likelihood for every forecast and simulated forward to give the median and uncertainty intervals^34–36^. With a value of 57.6, the mean WIS of case forecasts across weeks of the Poisson version of this baseline is worse than the values of all our agent configurations except for the *Do-it-all* with 63.1, while the mean WIS for death forecasts of 41.2 is worse than the values of all our agentic forecasts(Supp. Figure S14). Using the negative binomial baseline, the average WIS of 49.1 is comparable to the agentic settings, beating six of them and being beaten by the other seven. For death number forecasts, only the *Do-it-all* configuration has a higher average WIS of 33.2 in comparison to 33.1 of the baseline (Supp. Figure S15).

Analysing the evolution of WIS over time revealed that the agentic forecasts all peaked in the same weeks, which however sometimes differed from the baseline. For example, most LLM configurations display a peak in WIS for the forecast created on 2026-10-13, compared to the preceding and following weeks. The persistence baseline WIS did not exhibit a peak that week (Fig. 4). The comparison also showed that no single configuration consistently outperformed our baselines for any evaluation category at every forecast date. The best two configurations for forecasting case numbers were *All-data, Tool enabled, all tasks* and *Counts + Report Summaries, Tool restricted, isolated task*, producing better forecasts than the persistence baseline in 12 out of 19 weeks. For death forecasts, the *Counts, Tool restricted, isolated task* and *Counts + Report Summaries, Tool enabled, Isolated tasks* each were better than the persistence baseline in 11 of 19 weeks.

**Figure 4:**
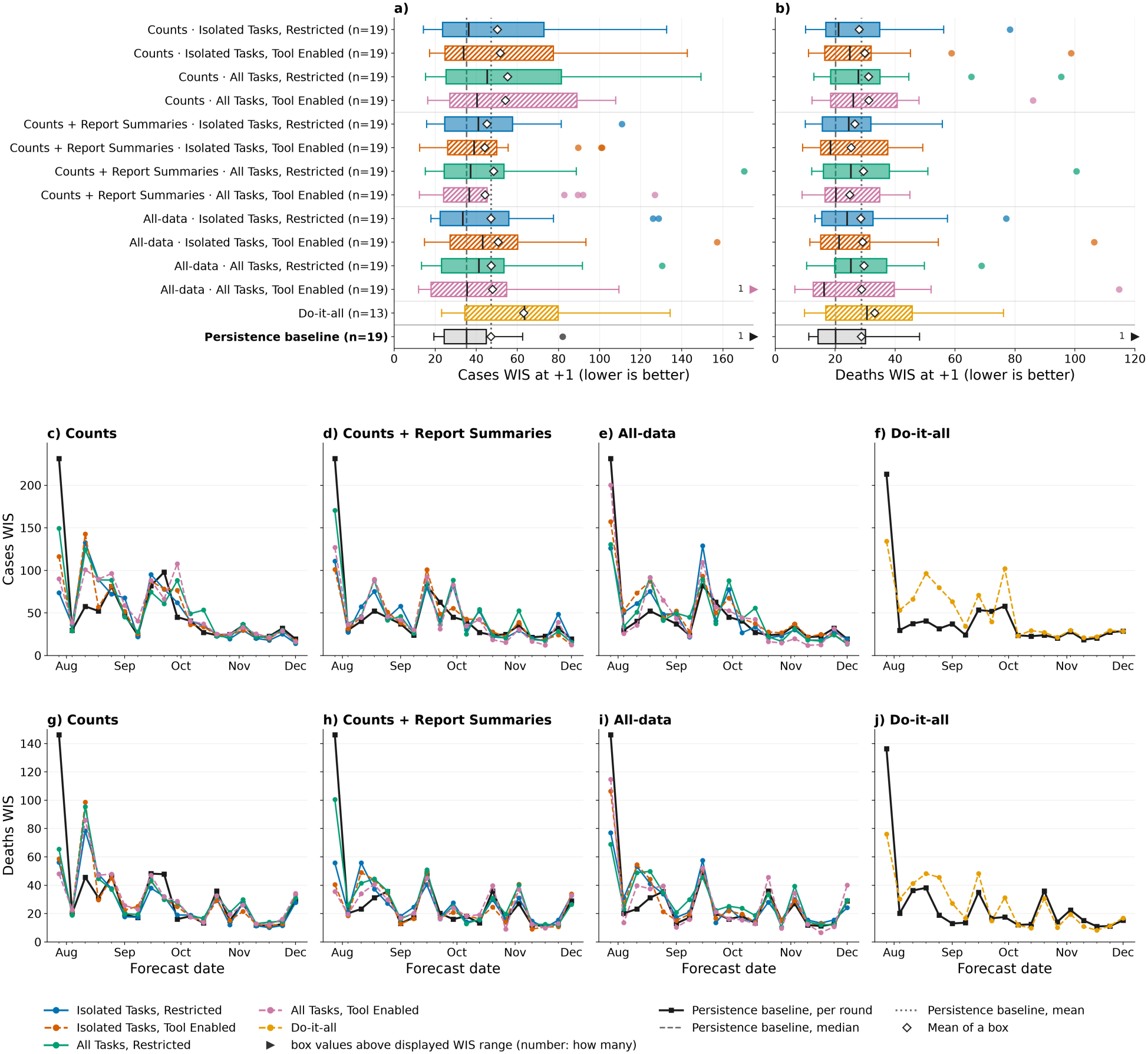
Comparison of weekly forecast quality with a persistence baseline. We calculated the WIS for each forecast and for the baseline, where the latter was produced using the same cutoff day. If different configurations defined different cutoff days for the same week, we used a majority vote to decide on the cutoff day for the baseline calculation for each axis. First row: Boxplots depicting median (black line) and mean (white diamond) WIS for all settings for a) case and b) death numbers. For the *Do-it-all* configuration, only forecasts were used that forecasted for a Sunday, as all other settings always did. For comparison, also a boxplot for the persistence baseline is shown together with dashed lines for its median and mean values. Second row: WIS over time for the case number forecasts for the c) *Counts*, d) *Counts + Report Summaries*, e) *All-data*, and f) *Do-it-all* configurations. Third row: WIS over time for the death number forecasts for the g) *Counts*, h) *Counts + Report Summaries*, i) *All-data*, and j) *Do-it-all* configurations. The persistence baseline changes between axes due to different cutoff date definitions.

To assess whether agents produced better results if they were specifically informed about well-performing baselines, we produced forecasts based on the *Counts, Isolated Task* setting in a new experiment starting from 2026-10-20. Concretely, we added to the forecasting instruction that the agent should benchmark simple baselines, such as, for example, a constant weekly increment, and produce a forecast that is better than those. However, this led to worse results. The mean WIS increased by 17.1% (17.2%) for the restricted (unrestricted) tool use and the case forecasts as well as by 11.1% (12.9%) for the death forecasts (Fig. 5). During the time frame of this experiment, the standard prompt was better than the persistence baseline for most of the forecasts; however, the baseline was better than most of the forecasts produced by the modified prompt. Across longer forecasting horizons, the standard prompt was also generally better than the modified prompt (Supp. Figure S16).

**Figure 5:**
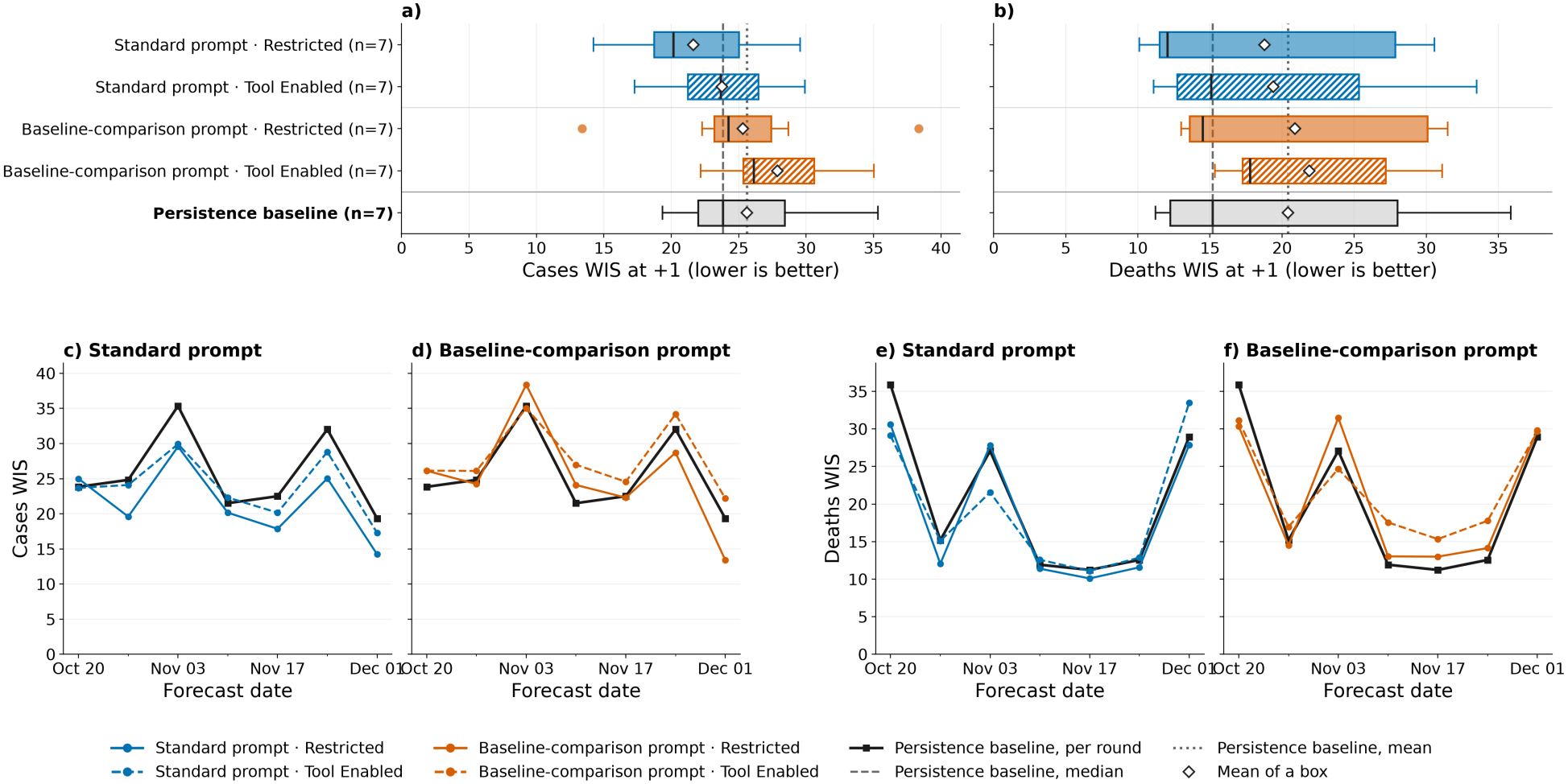
Weekly forecast quality for baseline-aware forecasts. Starting on October 20, 2026, we added baseline-aware configurations based on the *Counts* configurations, using a modified prompt that explicitly asks for comparisons with a baseline. All forecasts were generated using Claude. We calculated the WIS for each forecast and for the persistence baseline, where the later was produced using the same cutoff-day. First row: Boxplots depicting median (black line) and mean (white diamond) WIS for all settings for a) case and b) death numbers. Second row: WIS over time for case numbers and the c) standard prompt as well as the d) modified prompt and WIS for death numbers for the e) standard prompt and f) baseline-aware prompt.

Overall, the produced forecasts were not consistently better than a persistence baseline. However, depending on the choice of baseline, some or many configurations exhibited lower mean WIS, showing that they were also not consistently worse than simple baselines. Making agents perform their own comparison degraded performance slightly.

### Sources cited and their association with forecast performance

To better understand how forecast agents generate predictions, we examined their use of internal and external sources and how it related to forecast performance. Internal sources were files in the forecast task repository. We used file names, paths, and repository structure to classify them into five categories: preprocessed case and death counts, prepared summaries, previous forecasts, mobility data, and metadata or inventories. External sources were resources on the web. We counted a source from either group as cited if it appeared in an agent’s reasoning file, generated code, or summary. External sources were grouped into 11 categories covering public-health agencies, research publications, external model outputs, datasets, code and documentation, news, humanitarian organizations, teaching resources, and other web or social-media content. Classification used domains, URL paths, file types, titles, and retrieved publication metadata. Research publications were distinguished according to presumed peer-review status based on URL structure where a DOI, PubMed record, or journal domain alone was insufficient to establish peer review. Using these classifications, we asked three questions. (Q1) Which sources did agents cite, and which external sources did they access? (Q2) How did citation patterns differ across agent roles and forecasting settings? (Q3) Which source categories were associated with first-horizon WIS improvements when cited?

Our analysis on source citation and access (Q1) revealed that across forecast runs, the reasoning files contained approximately 20,000 references. About 12,000 were assigned to one of the five categories, 4,000 remained unresolved, and 3,500 referred to the current run’s own outputs and were excluded. Unresolved references included ambiguous directories, unmatched file names, and undated scripts that could not be linked to a specific forecast. For the category-level analysis, each category counted once per run. Across the runs, execution records documented access to 1,848 distinct web sources. Forecast agents cited 949 distinct web sources in their explanations or code, while web-facing summary agents cited 1,200 distinct URLs in their outputs. Of these, 91 accessed sources, 59 forecast-cited sources, and 39 summary-cited URLs remained unclassified and were included in the other-web category.

Our analysis on citation patterns (Q2) indicated differences between summary agents, structured forecast agents and *Do-it-all* agents (Figure 6a). Structured forecasting runs consistently cited the numerical case and death data, and frequently cited prior forecasts and metadata. Prepared summaries were cited whenever they were supplied. Among web categories, non-WHO public-health agencies, other research, and presumed peer-reviewed publications were prominent in the structured forecasting settings. Web-facing summary agents most frequently cited news and other web or social-media content. The self-directed *Do-it-all* forecast predominantly cited public-health agencies, news, humanitarian sources, and external model outputs, while presumed peer-reviewed publications were cited relatively infrequently. The *Do-it-all* forecasts also illustrated the distinction between citation and access. Their explanations and code contained no web citations in the first seven forecast rounds, although execution records documented access to web sources in each of these rounds. Citation reporting increased markedly from September 29 onwards for this setting, potentially caused by prompt reformulations (see Methods Section).

**Figure 6:**
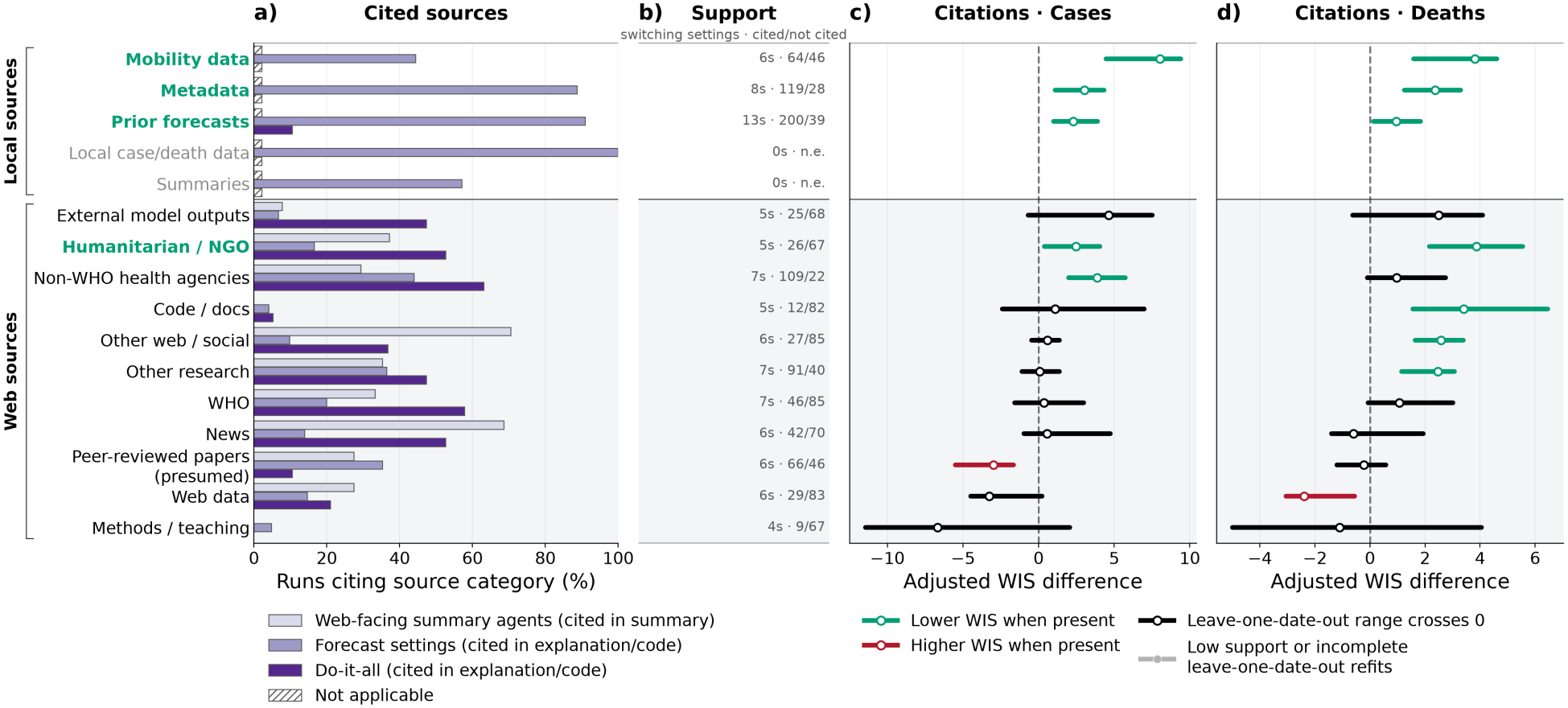
Prevalence of cited source categories and their associations with forecast performance. a) Percentage of runs citing each category among web-facing summary agents, structured forecasting settings, and *Do-it-all* runs. Hatching indicates non-applicable categories. b) Number of settings in which citation status varied across forecast dates, and numbers of cited and not-cited forecasts within those settings. These counts describe support for estimation, rather than the full regression sample. c–d) Adjusted WIS difference (*−β̂*) for case and death forecasts at horizon +1, estimated separately for each category with date, model-version, and exact-setting fixed effects and equal total weight per date. Positive values indicate lower WIS when the category was cited. Circles show full-sample estimates; bars span the estimable leave-one-date-out estimates and are not confidence intervals. Non-estimable associations are marked n.e.

To estimate how source categories were associated with first-horizon WIS improvements (Q3), we applied separate weighted linear additive models for each category and outcome, adjusting for forecast date, recorded model version, and exact forecasting setting, with equal total weight assigned to each forecast date (Figure 6b–d). Estimation required citation status to vary after accounting for these fixed effects. Categories whose citation status was constant within every setting, including local numerical data and prepared summaries, therefore had no separately estimable association.

Citations of mobility data, metadata, prior forecasts, and humanitarian or NGO sources were associated with lower WIS for both cases and deaths. Mobility data showed the largest WIS improvement for cases, while humanitarian or NGO sources had a slightly larger estimate than mobility data for deaths. Citations of non-WHO public-health agencies were also associated with lower case WIS, while code or documentation, other web or social-media content, and other research were associated with lower death WIS. Conversely, citations of presumed peer-reviewed publications were associated with higher case WIS, and citations of web datasets were associated with higher death WIS. Several other categories had leave-one-date-out ranges spanning zero.

To investigate the sensitivity of our conclusions to the effect model choice, we additionally used a Gamma generalized linear model with a log link and the same adjustment variables. This supported several of the findings of the linear model (Figure S17). Citations of mobility data, metadata, prior forecasts, non-WHO public-health agencies, other web or social media content, and news were associated with lower WIS for both outcomes, with estimable leave-one-date-out ratios remaining below one. For humanitarian or NGO sources, the case estimate also indicated lower WIS, but its leave-one-date-out range crossed one. The associations of presumed peer-reviewed publications with higher case WIS and web datasets with higher death WIS persisted.

The relationship between the number of cited source categories and WIS varied across configurations (Figures S18 and S19). In the *Counts, Tool Restricted* and *Counts + Report Summaries, Tool Restricted* configurations, forecasts citing more categories tended to have lower WIS, although some category counts were represented by few forecasts. *Tool Enabled* configurations showed no consistent monotonic relationship.

To conclude, citation patterns differed between agent roles. Structured forecasting runs consistently cited the numerical case and death data and frequently cited prior forecasts and metadata, whereas web-facing summary agents most often cited news and other web content. After adjustment for forecast date, model version and setting, citations of mobility data, metadata and prior forecasts were associated with lower first-horizon WIS for both outcomes in the additive and multiplicative analyses. Other associations depended on outcome and model specification. Citations of presumed peer-reviewed publications were associated with higher case WIS, and citations of web datasets with higher death WIS.

### Forecast methods and their association with forecast performance

Within the constraints of each forecasting setting, agents could draw on a range of resources and choose their own forecasting methods. To understand which methods they used and how those methods were associated with forecast performance, we used an LLM annotator to assign method labels to the saved forecast explanations. The predefined codebook for annotation used by the LLM annotator is provided alongside the other evaluation scripts. Both Claude (Opus 5.5) as well as Codex (GPT-6.1-Sol xhigh) were used as LLM annotators, and three randomly selected forecasts were additionally and independently manually annotated by two authors using the same codebook. Labels described the central forecasting method, parameter selection, uncertainty assessment, computation, additional methodological features, and use of spatial information. Case and death forecasts were labelled separately. Using these labels we asked 3 questions. (Q1) How consistent is labelling between Claude, Codex and the authors? (Q2) Which methods were predominantly used? (Q3) Which method labels were associated with first-horizon WIS improvements? The subsequent prevalence and performance analyses used the Claude-generated annotations.

Our analysis on the consistency between labels generated by Claude and Codex (Q1) covered 285 Claude forecast runs annotated by both systems, yielding 570 case/death annotation records. All method fields agreed exactly for 16% of case and 15% of death forecasts. Agreement was substantially higher when fields were considered separately (Figure S21), with values around 57% to 91% of agreements. The assessment of the human generated labels on three randomly selected forecast tasks frequently agreed with the LLM generated annotations. For four of the five annotation categories, at least two thirds of the human assigned labels were also assigned by Claude, although the LLMs often assigned additional labels (Supp. Tables S1 to S5). Given the small number of forecasts reviewed, this comparison provides a limited consistency check rather than a quantitative validation of the automated labels.

The analysis of the method prevalence across all agentic forecasts per outcome (Q2) revealed that count extrapolation was the predominant central method for cases, whereas death forecasts most frequently used ratio extrapolation, followed by statistical models (Figure 7a). A case-fatality-ratio-based component was identified in 99% of death forecasts, including forecasts whose central method received another label. No forecast was assigned a mechanistic compartmental model as its primary central method, not even in cases in which code execution was possible.

**Figure 7:**
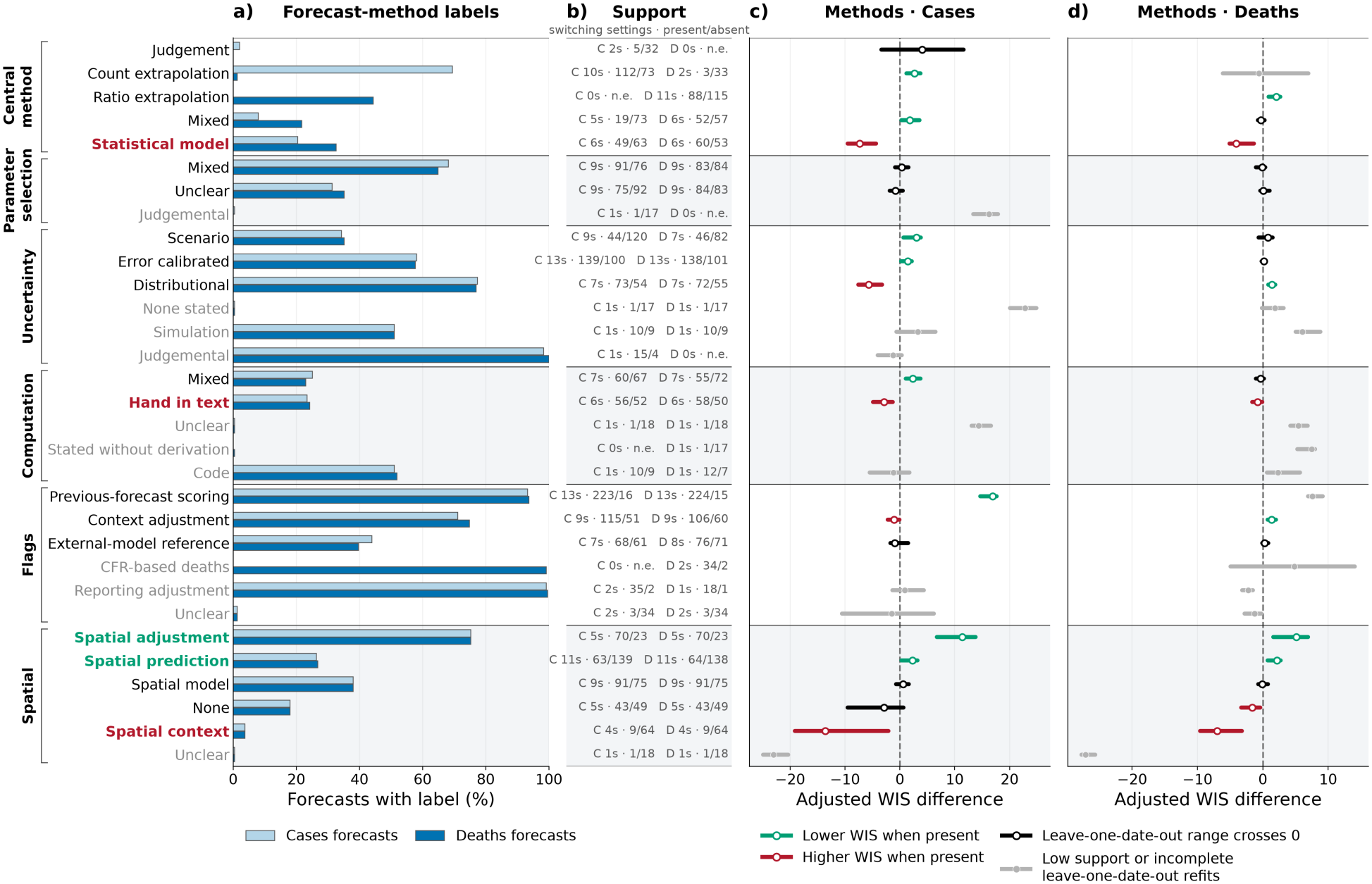
Prevalence of forecast-method labels and their associations with forecast performance. a) Label prevalence across case and death forecasts. Labels within multilabel dimensions may co-occur. b) Number of settings in which label status changed across dates and numbers of forecasts with and without the label within those settings, separately for cases (C) and deaths (D). c–d) Adjusted WIS difference (*−β̂*) for case and death forecasts at horizon +1, estimated separately for each method label with forecast-date, model-version, and exact-setting fixed effects and equal total weight per date. Positive values indicate lower WIS when the label was present. Circles show full-sample estimates; horizontal bars span the estimable leave-one-date-out estimates and are not confidence intervals. Grey estimates indicate limited support or incomplete leave-one-date-out refits. Non-estimable associations are marked n.e.

Parameter selection most often combined multiple sources, such as data-derived estimates, literature values, and judgemental assumptions (Figure 7a). Nearly all forecasts included a judgemental component in uncertainty construction, often alongside distributional assumptions, error calibration, scenarios or simulation. Reporting adjustments were also identified in nearly every forecast. Evaluation of previous forecasts was documented in approximately 90% of forecasts, while contextual adjustments occurred in 70% of case forecasts and 76% of death forecasts. These labels could overlap and therefore describe complementary aspects of the forecasting process.

To estimate how label categories were associated with first-horizon WIS improvements (Q3), again, we applied separate weighted linear additive models for each label and outcome, adjusting for forecast date, recorded model version, and exact forecasting setting (Figure 7b–d). For mutually exclusive classifications, each label was compared with all other classifications in that field combined. Some labels lacked the within-setting variation required for the effect estimation.

The largest WIS improvement among labels with adequate support were associated with using observed spatial information to adjust forecasts for both outcomes and with evaluating previous forecasts against observed outcomes for cases (Figure 7c–d). The latter association was also positive for deaths, but its leave-one-date-out refits were incomplete. The use of predicted geographical spread to inform the forecast were also associated with lower WIS for both outcomes. Count extrapolation was associated with lower case WIS, and ratio extrapolation was associated with lower death WIS. Statistical-model labels, arithmetic performed only in the explanation and forecasts where the reasoning talks about geography or spread, but doesn’t say that this changed the forecast values were associated with higher WIS for both outcomes. Distributional uncertainty was associated with higher case WIS, whereas using no spatial information was associated with higher death WIS. Context adjustment was associated with higher case WIS but lower death WIS. Estimates for rare labels, including count extrapolation as the central method for deaths, had limited support.

Equivalently to the source effect analysis, we investigated the sensitivity of our conclusions to the effect model choice by additionally applying a Gamma generalized linear model with a log link. This multiplicative analysis supported the main associations found with the linear model (Figure S20). Spatial adjustment (observed spatial information sets, changes or explicitly confirms the central values, their parameters or intervals) and spatial prediction was associated with lower WIS while not using any spatial information or only talking about reasoning or spread without indicating whether or how this changed forecasts was associated with higher WIS. Arithmetic performed only in the explanation were also again associated with higher WIS.

Overall, case forecasts were predominantly based on count extrapolation and death forecasts on ratio extrapolation, while no forecast used a mechanistic model as its central method. After adjustment for forecast date, model version and setting, spatial adjustment and spatial prediction were associated with lower first-horizon WIS for both outcomes in the additive and multiplicative analyses. Evaluating previous forecasts showed a large association with lower case WIS, while its death estimate had incomplete leave-one-date-out refits. Arithmetic performed only in the explanation and spatial context without an explicit forecast adjustment were associated with higher WIS for both outcomes. In the additive analysis, context adjustment was associated with higher case WIS but lower death WIS, while the leave-one-date-out ranges for mixed and unclear parameter selection spanned zero for both outcomes.

## Discussion

Evaluating agentic forecasts during an emerging outbreak is challenging because the evidence available to agents changes over time, and retrospective assessments risk contamination from outcomes already present in training data or accessible online. To address this challenge, we developed a flexible workflow for prospective evaluation and applied it to agentic forecasts issued during the 2026 Bundibugyo virus disease outbreak.

The workflow extends established practices for prospective forecast collection and reporting^25,26^ by documenting the evidence, tools, and execution records available to each agent. Its separation of evidence collection, forecast generation, and evaluation also supports the adaptation to new outbreaks. Researchers can change data sources, geographical scope, reporting schedules, targets, and agent configurations while retaining common evaluation requirements. We expect such applications to require configuration and validation of outbreak-specific components while preserving the overall workflow design. Whether the performance findings transfer to other outbreaks, pathogens, or models, is a separate question requiring new prospective evaluations.

Reliable repeated forecasting is a central motivation for using agents, as automation could help address the time and participation constraints of human forecasting^7,8,10^. While the Claude implementation sustained weekly submissions across multiple targets and configurations, the Codex implementation encountered barriers to continuity: biological-risk refusals prevented some tasks from producing forecasts, and usage limits ultimately stopped the series. Fallback models recovered some runs but introduced heterogeneity in the models producing the forecasts. Differences in how agents interpreted anchor dates introduced additional variation in forecasting intervals, further limiting comparability across runs. These experiences highlight the importance of automated validation of targets and outputs, continued human oversight, and documentation of model versions, usage limits, and tool permissions for interpreting agentic forecasting evaluations.

The comparison of the agentic forecasts to a persistence baseline showed – potentially to some surprise – that flexible reasoning and access to additional evidence did not yield a dependable predictive advantage in this outbreak. One possible explanation is that the relatively constant observed outbreak trajectory offered limited opportunities for contextual information to improve on recent trends, while additional assumptions introduced errors. Interestingly, in the shorter experiment beginning on October 20, explicitly drawing attention to a baseline slightly worsened forecasts relative to the standard prompt, suggesting that awareness of a strong benchmark alone was insufficient to improve predictions. Outbreaks with clearer turning points could provide a different test of contextual reasoning.

Our analysis of the saved explanations and code investigated how agents translated evidence into forecasts. Count extrapolation was the most frequently used method for case forecasting, while ratio-based approaches are the most frequently used method for deaths. To our surprise, the agentic forecasts did not use compartmental models of any kind as its primary method. Spatial adjustments and predictions were associated with lower weighted interval score (WIS), likely reflecting the heterogenous spatial structure of the outbreak, even though we only generated national forecasts. Yet, the association between statistical-model labels and higher WIS does not establish that statistical modelling is detrimental.

A few limitations constrain the overall conclusions. First, the reasoning files these results are built upon might not provide a complete account of evidence use due to them being self-reported by the agents. Agents may have selected specific methods for more difficult forecasts, and their implementation and parameter choices may have varied. Hence, these findings motivate controlled experiments, testing whether enforcing the agents to use aforementioned methods improve a common forecasting procedure. Second, the performance analysis covers only one outbreak. Furthermore, targeting the national cumulative numbers, the only value reported by WHO in a tabular format, masks the spatial heterogeneity of this outbreak. Third, the evaluation concerned reported counts, future work could investigate methods to validate the other forecasting targets. Finally, prompts and task definitions changed in response to refusals, changes in outbreak status, and clarification of output requirements. These adaptations, together with differing anchor dates, constrain comparisons over time. As these systems become more stable, for example by introducing auto-continue after usage limit resets, future research will find it easier to make comparisons over time and thus, for example, to identify temporal improvements.

In conclusion, in out study, current stage agentic forecasts based on publicly available versions of frontier models do not substantially outperform baseline forecasting approaches. This may reflect the difficulty of the forecasting task or the need for more explicit guidance on how to translate evidence into predictions. Structured workflows for agentic model construction, which are currently being explored in epidemiology^16–18^ as well as other fields^17,37,38^, suggest one way to provide such guidance. For example, agents could start from a common baseline and document and justify each adjustment. Workflow descriptions aimed at human forecasters could provide protocols also for agents^39^. Future studies could then test separately whether contextual evidence, feedback from previous forecasts, or explicit calibration procedures improve forecasts over matched target intervals. The pipeline provides a practical starting point for these studies. More broadly, the prospective evaluation strategy, with timestamped submissions and auditable records, can be applied across outbreaks and forecasting systems to assess forecast performance, reliability of delivery, and adherence to the specified targets.

## Materials and Methods

### Workflow Details

#### CI orchestrated workflow

We implemented the forecasting workflow in two ways, one for Claude and one for Codex. Both implementations followed the same experimental design but used different mechanisms to isolate tasks, schedule runs, and collect outputs.

For Claude, we separated different tasks by using different GitHub repositories, which were not publicly accessible during the study period. The LLM agents were run completely remotely using “Claude Code Remote” with access to the corresponding repositories, using default environments on Anthrophic’s infrastructure. Each forecasting repository held one configuration of provided evidence and tool-use, while the task organization was split up between different subagents orchestrated by one main session per repository. Access to bash, the internet or files is realized via the settings in the subagent prompts. The data was shared by the data repository using GitHub actions. The *Do-it-all* agent as well as the evidence collection started at 1 am (UTC+1), with the *Tool Enabled* settings following immediately afterwards. The tool-restricted settings were started five hours after the finishing of the evidence collection to distribute load across multiple five-hour usage accounting sessions.

Delays and time triggered runs were started by either scheduled sessions in Claude Code or via Cloudflare, to circumvent GitHubs automatic load balancing, which may delay or bring forward timed executions. The agents were asked to commit their results and create pull requests in their repositories, which were then automatically merged. Permission handling for committing the transcripts changed over time from asking for permission to denying permission unless explicitly asked for it, to allowance, without us having influence on this.

For Codex, sandboxing was realised via different docker instances. Task scheduling was set up in a comparable manner to the Claude instance, although we did not let the agents create pull requests. Instead, the results are collected from the different instances once all the agent calls terminated and then committed and pushed to one shared repository. Access to bash, the internet, or data is all realised via the docker settings. A detailed setup is provided as markdown file *Setup.md* within the Codex GitHub repository.

#### Data collection

The collection of situation reports and case and death numbers was automatized using Python scripts, which are available in the repositories in Ebola-Data-Claude and Ebola_data_Codex (detailed links are provided in the Availability Section). The script scans websites hosted by Africa CDC, the WHO’s regional office for Africa, and DRC’s Institut National de Santé Publique (INSP). DRC’s national cumulative numbers are taken from the INRB-UMIE repository^28^, and, if this repository is outdated, missing values are filled with values from INSP reports. If INSP report and the INRB-UMIE repository contradict each other, we record this and occasionally chose the INSP numbers after manual oversight.

#### Prompts

The prompts for forecasting tasks all followed a unified scheme, establishing rules on data discipline, output format and self-checks, and a workflow for forecasting consisting of evidence selection, target definition and forecasting. Prompts were held as close to each other as possible, taking into account the different data and tool availability as well as forecasting tasks. Prompts for Claude and Codex were the same, except for the standardized subagent headers that Claude used.

The prompts were, apart from one minor fix after the first week, changed once for Claude and twice for Codex over the course of this study to account for changes in the outbreak and external factors. On August 3rd, 2026, we reformulated prompts and added a “Public Health Safety Boundary” section, trying to avoid the false positive flagging of tasks (see Section on “Task failures limited the availability of agentic forecasts”). This formulation was then later used also for Claude on September 28th, 2026. While originally we produced forecasts for both DRC and Uganda, we removed the latter on the same occasion, following the end of its outbreak^40^. To give more freedom to the agents when choosing methods, we also removed every mention of a case fatality rate for death forecasts and in order to produce more detailed forecasts, we increased the uncertainty interval coverage from 50% and 90% intervals to 10% to 90% in 10% increments. Additionally, we instructed agents specifically to learn from their previous quantitative forecasts, not just from their previous reasoning files. After October 6, we discontinued the isolated tasks for cross-border spread and changes in the epidemic curve.

All versions of the prompts are provided under 10.5281/zenodo.25289598 with one example prompt reprinted in Supplementary Note S1.

#### Stochastic Repetition

To assess the stochasticity of the generated forecasts, we ran the *numbers, offline* forecast for September 8, 2026, five times in total (the original run and four repetitions), spread across two days. We used the current state of the repository, removed the newly generated forecasts, and used new sessions. However, all data was stored on the same machine. We moved forecast outputs to a different directory and deleted the session history, making data leakage between sessions less likely.

### Evaluation Methods

#### Weighted interval score (WIS)

For an observed count *y*, a predicted median *m* and central 50% and 90% prediction intervals, WIS was computed as

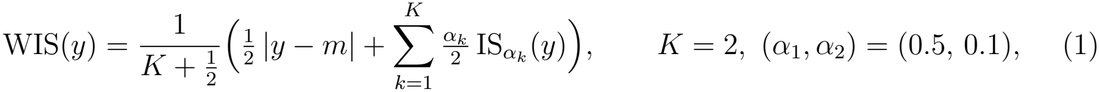

where 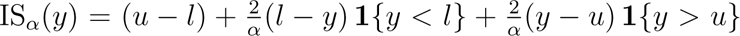 is the interval score of the central (1 *− α*) prediction interval [*l, u*], and **1***{·}* is the indicator function^31,41^. Lower WIS indicates better forecast accuracy; the score has the same units as the outcome (case or death counts). Cases and deaths were evaluated separately. WIS required an observed outcome, a non-missing median and two complete intervals with *l ≤ u*.

#### Baselines

We calculated all baselines using the revised surveillance data. This does not include revisions to official data, but corrections to the extracted timeseries. While this improves the performance of the baseline, it is a more fair comparison as some agents did notice and handle inconsistencies in the numbers provided to them.

#### Persistence Baseline

We use a persistence baseline definition that is also used by a different Bundibugyo Virus Disease outbreak forecasting project to facilitate future comparison between forecasts^33^. Let *Y_di_* be the cumulative reported numbers up to day *d_i_*. For a baseline starting on day *k*_0_ with forecasting horizon *h*, the evolution over the last *h* days, *µ* = *Y_k_*_0_ *− Y_k_*_0_*_−h_* is the center of a random walk of length *h*, floored at zero. The steps are sampled independent and identically distributed from 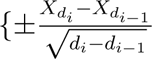 where *X_di_* = *Y_di_ − Y_di−h_*. To generate a median baseline value and uncertainty intervals, 10000 realizations of that random walk are sampled.

#### INARCH Baseline

As a second baseline class we use the INARCH(*p*) model^34–36^ without seasonality, with either Poisson or negative binomial counts resulting in baseline two and three. It is fitted to daily counts *y_t_*, the differences of the cumulative reports up to the data cutoff *k*_0_. The expected count of day *t* is 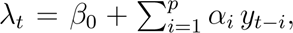 with *y_t_ ∼* Poisson(*λ_t_*) or negative binomial with mean *λ_t_* and variance *λ_t_*(1 + *λ_t_/ϕ*). The parameters (*β*_0_ *>* 0, *α_i_ ≥* 0, ∑*_i_ α_i_ ≤* 1, *ϕ >* 0) are estimated by maximum likelihood for every baseline forecast. From each fit, 10 000 simulated trajectories of daily counts are summed over the target interval to produce the median and the uncertainty intervals. The order *p* minimises the mean WIS of daily one-week ahead forecasts until the start date of this study. *p* = 10 (cases) and *p* = 6 (deaths) for Poisson counts, *p* = 7 and *p* = 5 for negative binomial counts.

#### Source citations

Sources were grouped into 16 categories using rule-based classification of URL hosts and repository paths. A forecasting run was counted as citing a category if its saved reasoning or code blocks contained an explicit URL, local file path or resolvable web citation in that category. A run of a web-facing summary agent (news, social media or flexible research) cited a category if the findings it added to the cumulative summary files listed a source in that category. Citation indicates an explicit reference to a source and does not establish access to that source or its influence on a forecast. Each run counted at most once per category, but could cite multiple categories. Local categories were inapplicable to the summary-agent cohort, whose source entries contain web URLs; prepared summaries were inapplicable to *Do-it-all*.

#### Classification of web sources

Web sources were classified deterministically using publisher or domain information, URL paths, file types, available titles, and automatically retrieved publication metadata. The analysis distinguished 11 categories: WHO sources; other public-health agencies; presumed peer-reviewed publications; other research; external forecasts and model outputs; web datasets and dashboards; code and documentation; news; humanitarian and NGO sources; methods and teaching resources; and other web or social-media content. Other research included preprints, academic pages, and publications with unconfirmed review status. Unclassified URLs and repository pages of unknown content were retained within the other-web category.

Recognized agency, news, humanitarian, repository, educational, and other non-publication sources were classified before assessing scholarly publication status. Plausible scholarly candidates were then evaluated using their host, URL path, resolved destination, publication identifiers, and retrieved metadata. Preprints were identified from these attributes or explicit publication-type information. URL exclusions, article types, and title labels identified material such as comments and editorials, for which peer-review status remained unconfirmed. Presumed peer review required either a configured journal-specific article URL or DOI rule, or an exact journal ISSN match to a configured policy together with a suitable article type. A DOI, a PubMed or PMC record, or a journal domain alone was insufficient to establish peer review.

#### Citation prevalence

For each run, we constructed a binary indicator for whether at least one source in each category was cited. Repeated citations within a category counted once, while a run could cite multiple categories. Citation prevalence was calculated separately for web-facing summary agents, structured forecasting runs, and self-directed *Do-it-all* runs. Local categories were treated as non-applicable to the summary-agent citation records, which contained web URLs, and to the *Do-it-all* cohort under the local-input definition above. Counts of individual references, distinct sources, and runs citing a category were reported separately because they represent different units of analysis.

#### Forecasting-method labels

LLM-based annotators operating through Claude Code labelled the DRC case and death forecasts separately, following a written codebook (which is provided in the GitHub repository). Their inputs contained saved explanations, extracted code, execution references and run metadata. They were instructed not to consult forecast CSVs, other data or the web, and were not provided with evaluation scores for the forecasts being labelled. Labels covered six dimensions: central method, parameter selection, uncertainty construction, computation, flags and use of spatial information. Several dimensions allowed multiple labels. Prevalence was computed separately for each metric over the outputs with available explanations, verified run linkage and completed labels, pooling all 13 settings. Of the 247 selected forecast outputs, eight had unverified revision provenance and were excluded, leaving 239 labelled outputs per outcome. The separate annotator-agreement analysis included 285 Claude forecast runs from the 13 main settings and the two baseline-aware prompt settings, yielding 570 case/death annotation records.

#### Association with WIS

We analysed each source category or method label *j* separately for cases and deaths using a weighted linear model with additive fixed effects^42^:

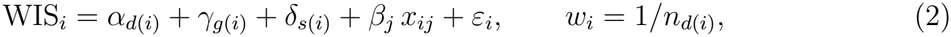

where *d*(*i*), *g*(*i*) and *s*(*i*) denote forecast date, recorded model version and exact setting. Model version was constant in the scored Claude cohort and therefore provided no additional adjustment beyond the date and setting effects. The binary indicator *x_ij_* denotes whether forecast *i* cited category *j* or carried label *j*. Here, *n_d_*_(_*_i_*_)_ is the number of forecasts from date *d*(*i*) in the fitted sample, so each date receives equal total weight, even if forecasts partially failed. We obtained the coefficient by weighted residualisation of *x_ij_* on the fixed effects, followed by weighted regression of WIS on the residualised indicator, using the same weights in both steps^43,44^.

We report *−β̂_j_* as the adjusted WIS improvement, so positive values indicate an association with lower WIS. Estimation requires variation in the indicator after accounting for the fixed effects. In particular, at least one setting must change citation or label status across dates (a *switching setting*); this condition alone is not sufficient if the remaining variation is explained by the date effects. All eligible settings enter the model, including non-switching settings, which can contribute to the estimation of date effects. Setting effects absorb stable differences between settings, including differences in the inputs available to agents. Co-occurring source categories or method labels were not mutually adjusted. We interpret the coefficients as descriptive, adjusted associations, not causal effects or simple averages of setting-specific effects.

We assessed sensitivity by omitting all forecasts from one date at a time and refitting the model. We note that a narrow leave-one-date-out range need not imply strong support: omitting a date that supplies the only identifying variation makes the coefficient non-estimable, and that refit is absent from the displayed range.

### Implementation and availability

We share all prompts, code and outputs generated during this study via repositories and on zenodo.

We used one data collection repository and eleven forecast repositories for the Claude setting, and one joined data and forecast repository for Codex. They can be found at

- https://github.com/kilianvolmer/Ebola-Data-Claude (Evidence collection),
- https://github.com/kilianvolmer/Ebola-Forecast-Claude-Numbers (*Count, Tool Restricted* configuration),
- https://github.com/kilianvolmer/Ebola-Forecast-Claude-Numbers-Full (*Counts, Tool Enabled* configuration),
- https://github.com/kilianvolmer/Ebola-Forecast-Claude-Numbers-Interventions (*Counts + Report Summaries, Tool Restricted* configuration),
- https://github.com/kilianvolmer/Ebola-Forecast-Claude-Numbers-Interventions-Full (*Counts + Report Summaries, Tool Enabled* configuration),
- https://github.com/kilianvolmer/Ebola-Forecast-Claude-all-data (*All-data, Tool Restricted* configuration),
- https://github.com/kilianvolmer/Ebola-Forecast-Claude-all-data-Full (*All-data, Tool Enabled* configuration),
- https://github.com/kilianvolmer/Ebola-Forecast-Claude-Numbers-Base (*Counts, Tool Restricted* configuration with baseline added),
- https://github.com/kilianvolmer/Ebola-Forecast-Claude-Numbers-Base-Full (*Counts, Tool Enabled* configuration with baseline added),
- https://github.com/kilianvolmer/Ebola-Forecast-Claude-no-limits (*Do-it-all* setting with Claude Opus 5),
- https://github.com/kilianvolmer/Ebola_Forecast_Opus (*Do-it-all* setting with Claude Opus 5.5),
- https://github.com/kilianvolmer/Ebola_Forecast_Fable (*Do-it-all* setting with Claude Fable 5.1),
- https://github.com/schminin/Ebola_data_Codex (Codex settings).

Each of these repositories contains (if applicable) prompt definitions, forecasts, reasoning files and transcripts. The truth data used for the evaluation can be found in the data repositories.

Additionally, we have one evaluation repository that assumes access to all of the repositories mentioned above and provides the Python code used to analyse the results and create the presented figures. This repository can be accessed at: https://github.com/schminin/Workflow_Evaluation_Ebola

### AI disclosure

We used models from Anthropic and OpenAI to write and review code, run analyses, and draft and edit the manuscript text. The authors directed this work, checked all outputs and take responsibility for the content.

## Data Availability

All data produced are available online at https://doi.org/10.5281/zenodo.25289598.

## Acknowledgments

This work was supported by the Deutsche Forschungsgemeinschaft (DFG, German Research Foundation) under Germany’s Excellence Strategy (EXC 2047—390685813, EXC 2151—390873048) and via the project MESID (project no. 528702961), by the European Union via ERC grant INTEGRATE (GA 101126146), and by the University of Bonn (via the Schlegel Professorship of J.H.). This study is funded by the National Institute for Health and Care Research (NIHR) Health Protection Research Unit in Health Analytics & Modelling, a partnership between the UK Health Security Agency, Imperial College London and the London School of Hygiene & Tropical Medicine (grant code NIHR207404). The views expressed are those of the author(s) and not necessarily those of the NIHR, UK Health Security Agency or the Department of Health and Social Care.

Furthermore, we want to thank Roy Gusinow, whose question during a talk by SF started this project.

## Author contributions

**Conceptualization:** NS, KV, SF, JH

**Methodology:** NS, KV, SF, SA, JH

**Data Curation:** NS, KV

**Formal Analysis:** NS, KV

**Investigation:** NS, KV

**Supervision:** SF, SA, JH

**Funding Acquisition:** JH

**Visualization:** NS, KV

**Writing – Original Draft:** NS, KV

**Writing – Review & Editing:** All authors

## Research Ethics statement

The study used only openly available, de-identified data from situation reports published by the World Health Organization, the African Centers for Disease Control and Prevention, and the Institut National de Sante Publique as explicit input. No new data were collected from human participants, and no ethical approval was required.

Forecasts and estimates generated for this study are experimental and not designed to inform outbreak response. They should be treated with caution.

