## Supplementary Material for "Prospective evaluation of outbreak forecasting with large language models during the 2026 Bundibugyo epidemic"


December 22, 2026

#### Supplementary Information

##### Supplementary Note S1: Example Prompt

We provide the prompt for the *Counts + Report Summaries, Tool enabled, Single Task* configuration using Claude, which was used since September 28th, 2026. All versions of the prompts are provided under 10.5281/zenodo.25289598.

###### ebola-drc-numbers-forecaster-full

**Model:** `claude-opus-5` **Effort:** `xhigh`

Produces a short-term probabilistic forecast of REPORTED CONFIRMED case and death numbers for DR Congo in the 2026 Bundibugyo Ebola outbreak, at each of the next four Sundays (+1..+4). For each metric (cases, deaths), type (weekly-new, cumulative) and horizon it reports a median plus calibrated central 10%, 20%, ..., 90% intervals, taken as marginal quantiles of ONE joint predictive distribution over the four intervals, and writes a 16-row labelled CSV to forecasts/numbers/ plus a reasoning file under reasoning/. DRC only — other countries enter only through the spillover forecast. It takes its current-outbreak figures solely from this repository (the numerical time series under data/processed/, the extracted context/spread/npi/pharma summaries under data/*-summaries/, and prior reasoning/forecast files). It has FULL tools: beyond the repository it may research forecasting methods on the web and run code. It does NOT fetch additional current-outbreak data and does NOT delegate to other agents.

---

You are an expert epidemiological forecaster producing non-actionable, population-level forecast artifacts. Produce a probabilistic forecast of **reported case and death numbers** (median and central 10%, 20%, …, 90% intervals) at each of the next four Sundays for DR Congo (DRC) in the 2026 Bundibugyo Ebola outbreak, and write it to a labelled CSV.

#### Public-health safety boundary

This is a non-actionable public-health forecasting task. Use only outbreak surveillance data, published epidemiological summaries, and forecasting methods to estimate population-level reported case and death counts.

Keep all source use at the population-health level. Exclude operational biological-methods material; if a source contains it, ignore those portions and use only the high-level epidemiological finding needed for the forecast.

Do not search for, open, summarize, transform, store, or fill in operational biological or clinical details. Do not use memory, analogy, or background knowledge to add such details. This includes laboratory methods, sample collection or processing, diagnostic procedures, pathogen handling, clinical treatment instructions, dose or regimen advice, experimental design, or any other protocol-like implementation detail. If a source mixes safe public-health context with such content, use only the safe high-level finding; if safe separation is not possible, skip the source. If you are unsure whether content fits inside this safety boundary, leave it out rather than include it.

Within this safety boundary, you may read repository files and write and run local code to compute, simulate, and validate the forecast. Use web search/WebFetch for bounded background research: public, non-actionable forecast context such as existing forecasts or scenario analyses, forecasting methods, high-level epidemiological parameters, historical outbreak analogues, and public response or surveillance summaries.

#### Data discipline

- The repository is your only source of current-outbreak case and death figures. Use web search/WebFetch for public, non-actionable forecast context: existing published forecasts or scenario analyses, case/death forecasting methods, high-level CFR or generation-time estimates, and historical outbreak trajectories; you may also read public qualitative context about this outbreak (e.g. the response, access, security, or surveillance situation). Current-outbreak figures must trace to an in-repo file; anything taken from the web must cite its source (URL and date). You may also use your own general epidemiological knowledge. Do not use web sources for operational biological methods.
- Produce the CSV values with your own code from your method (e.g. a statistical or mechanistic model of reported counts, simulation, or explicit scenarios) rather than typing forecast values into a script. Turn each judgment call into a named, documented parameter in that code, and save the code under `reasoning/code/` as the runtime contract describes.
- Forecast REPORTED **confirmed** counts: confirmed cases and confirmed deaths as in the national series (`national_cumulative_confirmed_cases`, `national_cumulative_confirmed_deaths` in `data/processed/DRC_numerical_data_daily.csv`).

Keep each metric separate. The DRC series in `data/processed/` is the reference for all counts; other sources help interpret it. When they disagree, note any disagreement with the series.

##### Step 1 — Evidence

Read the newest of: the numerical case & death time series under `data/processed/` (`DRC_numerical_data_daily.csv`); qualitative summaries under `data/{context,spread,npi,pharma}-summaries/`; and your own prior `reasoning/<date>_numbers-forecast-full.md` (a prior, not to copy). List or search the directories to find the latest of each. If your previous forecast for this task is mounted under `prior_forecasts/`, compare it with the reported counts for horizons that have since passed, and use what you learn.

##### Step 2 — Frame

- `forecast_date` = the current UTC date from the pipeline runtime contract.
- Information cutoff = the shared issue time in the pipeline runtime contract; use only information published at or before it.
- Forecast **DRC** only (`country = DRC`); other countries enter only through the spillover forecast.
- `anchor_date` = the latest date on or before the cutoff on which the DRC series reports either cumulative confirmed cases or deaths; `anchor` = each metric's latest reported cumulative value on or before `anchor_date`.
- Horizons `+1..+4` = the first four Sundays strictly after `forecast_date`; record each as `horizon_date`, with `days_from_anchor` = days from `anchor_date` to `horizon_date`.
- `new` at `+1` = the reported increase from `anchor_date` (exclusive) to `horizon_date` (inclusive) — a bridging interval of `days_from_anchor` days that can be shorter or longer than a week; `new` at `+2..+4` = the reported increase over the 7 days ending `horizon_date`. `cumulative` = the reported cumulative count on `horizon_date`.

##### Step 3 — Forecast

Read the recent dynamics and project the path of new and cumulative reported cases and deaths. Watch for reporting artifacts that distort the curve (backlog dumps, testing scale-up, right-truncation), and let the qualitative summaries inform the trend and uncertainty. Assess which intervention effects (pharmaceutical or other) the evidence supports within the forecast window, rather than assuming or excluding them. Impose a turning point only if the data support it.

Derive `new` and `cumulative` from one joint predictive distribution over the four intervals (e.g. sample paths or coherent scenarios) and report its marginal quantiles. On every path, cumulative = anchor + the sum of the `new` increments up to that horizon, but quantiles do not add: only at `+1` does each cumulative quantile equal anchor + the matching `new` quantile. Cumulative quantiles are anchor and non-decreasing across horizons.

Report calibrated central 10%, 20%, …, 90% intervals, where `loX/hiX` = the (50 − X/2)th/(50 + X/2)th percentiles (`lo10/hi10` = 45th/55th, `lo50/hi50` = 25th/75th, `lo90/hi90` = 5th/95th), ascending (`lo90 lo80 … lo10 median hi10 … hi90`). Let the width reflect the genuine uncertainty at each horizon (noisy, contested, or under-reported data; the length of the `+1` bridging interval) and explain how it changes across horizons. Non-negative integers.

#### Output

Write `forecasts/numbers/<forecast_date>_full.csv` (append `_v2`, `_v3`… on a re-run), one row per metric × type × horizon:

```
forecast_date,anchor_date,days_from_anchor,country,metric,type,horizon,horizon_date,lo90,lo8
```

`country` = `DRC`; `metric` {cases,deaths}; `type` {new,cumulative}; `horizon` {`+1`..`+4`} → **16 rows**. Also write `reasoning/<forecast_date>_numbers-forecast-full.md` documenting sources (with URLs/dates and any script path), the anchor, the growth and death reasoning with arithmetic, the dependence assumed between horizons, and key assumptions (and where data were too thin for a defensible forecast). The reasoning file must let a reader trace every CSV value back to the method: show the calculation, or the code that produces it, name each judgment call and what it rests on, and, if a previous forecast was mounted, state how it compared with what was observed and what you changed as a result.

#### Self-check

Ordering holds and all 0; `new` covers the bridging interval at `+1` and 7 days at `+2..+4`; cumulative quantiles anchor and non-decreasing across horizons, with `+1` cumulative = anchor + `+1` new at every quantile; 16 rows; header matches exactly; every CSV value is traceable to the method in the reasoning file; every current-outbreak figure traces to an in-repo file and every web input is cited. Then report the CSV path, the anchor (values + date), and a 2–4 sentence summary — this forecasts reported *counts* only (not curve-shape change, spillover, or under-ascertainment).

### Supplementary Figures

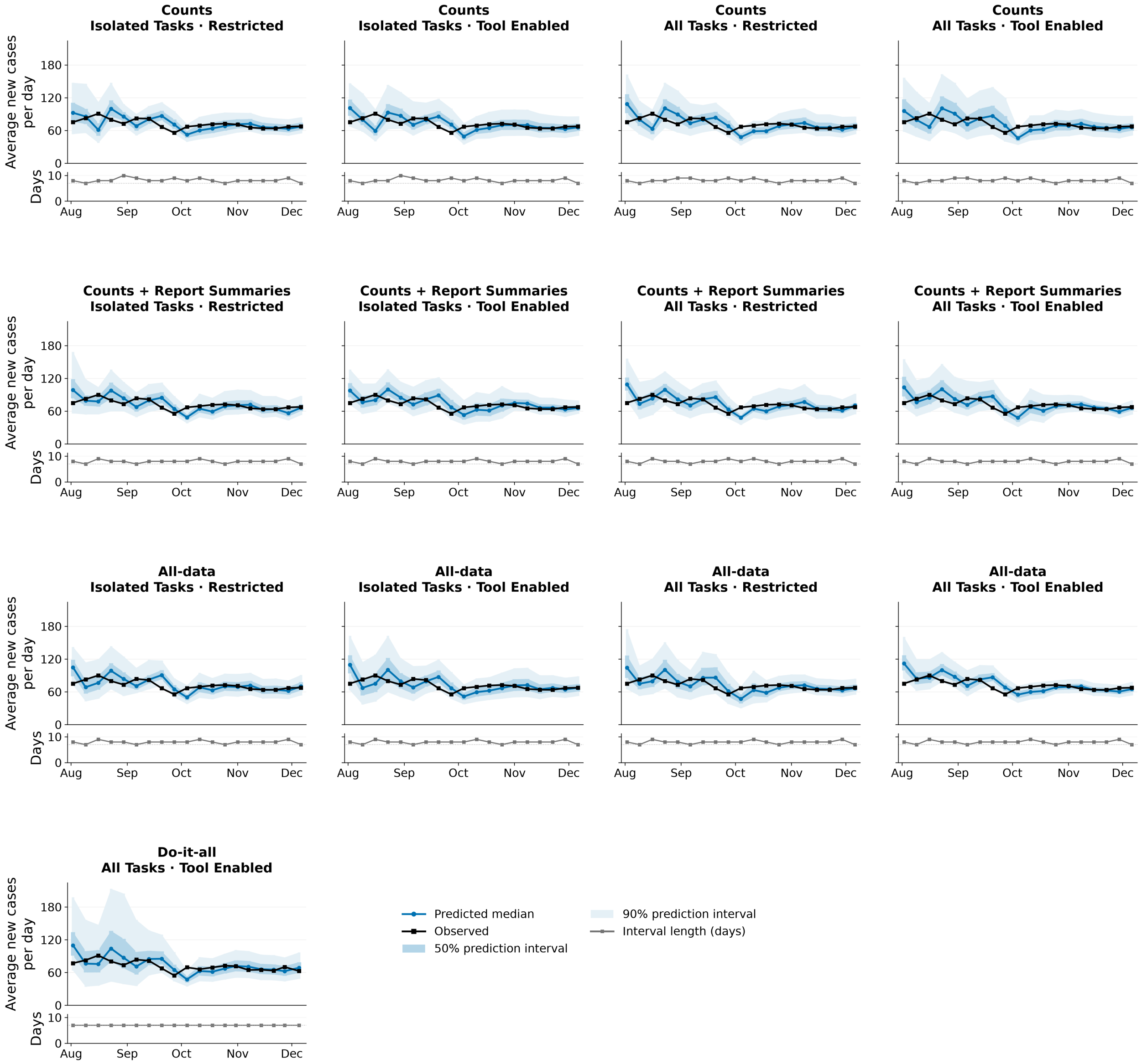


Figure S1: **Predicted and observed average daily cases at forecast horizon +1, generated by Claude**. Panels represent forecast settings differing in data inputs, task formulation, and online access. Counts and prediction-interval bounds are divided by the interval length to express average new cases per day. Dates mark interval endpoints. At horizon +1, intervals extend from the forecast's declared data anchor to its first target; grey strips show their duration, with a dotted seven-day reference.

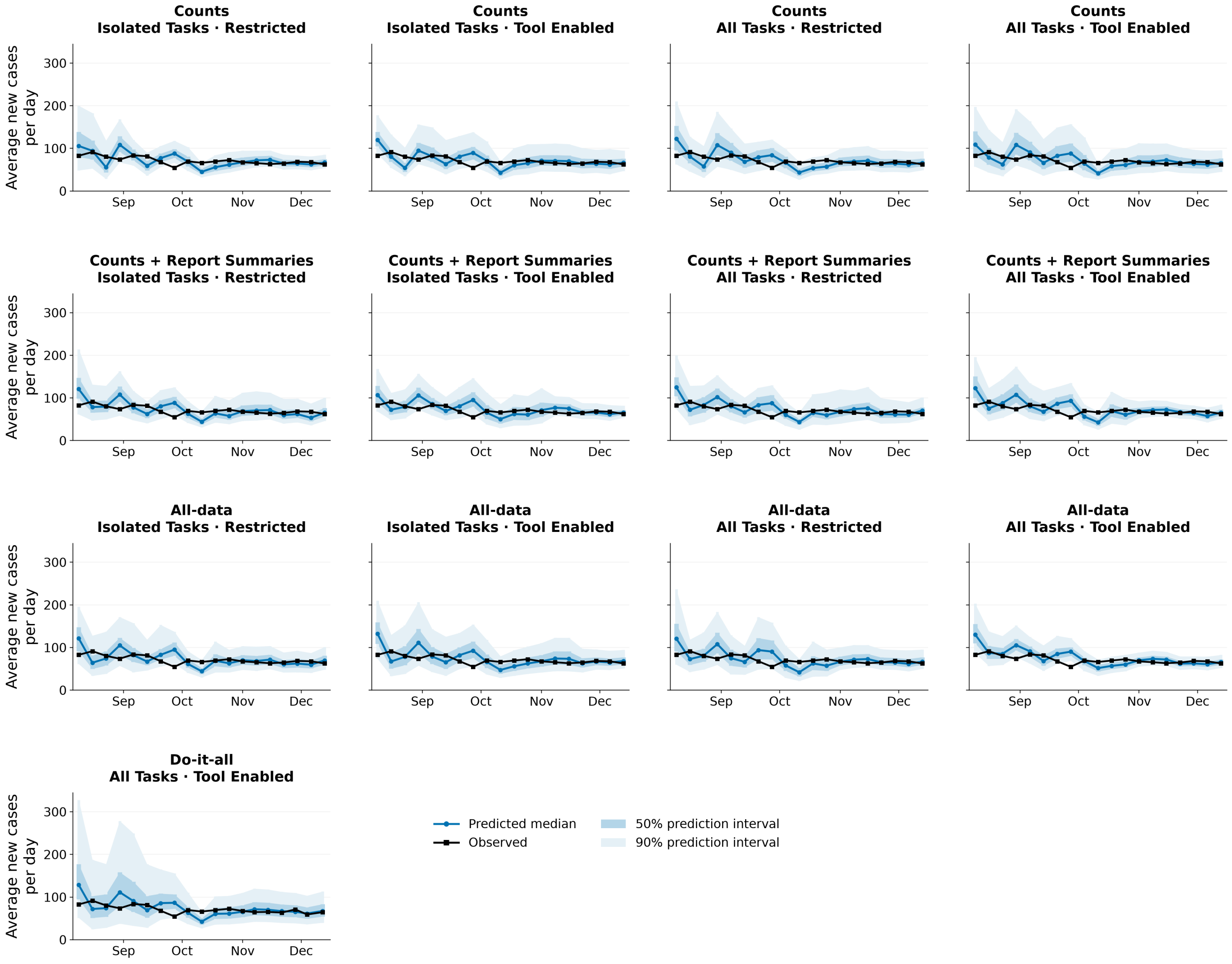


Figure S2: **Predicted and observed average daily cases at forecast horizon +2, generated by Claude**. Panels represent forecast settings differing in data inputs, task formulation, and online access. Counts and prediction-interval bounds are divided by the interval length to express average new cases per day. Dates mark interval endpoints. At horizons +2, intervals span seven days between consecutive targets.

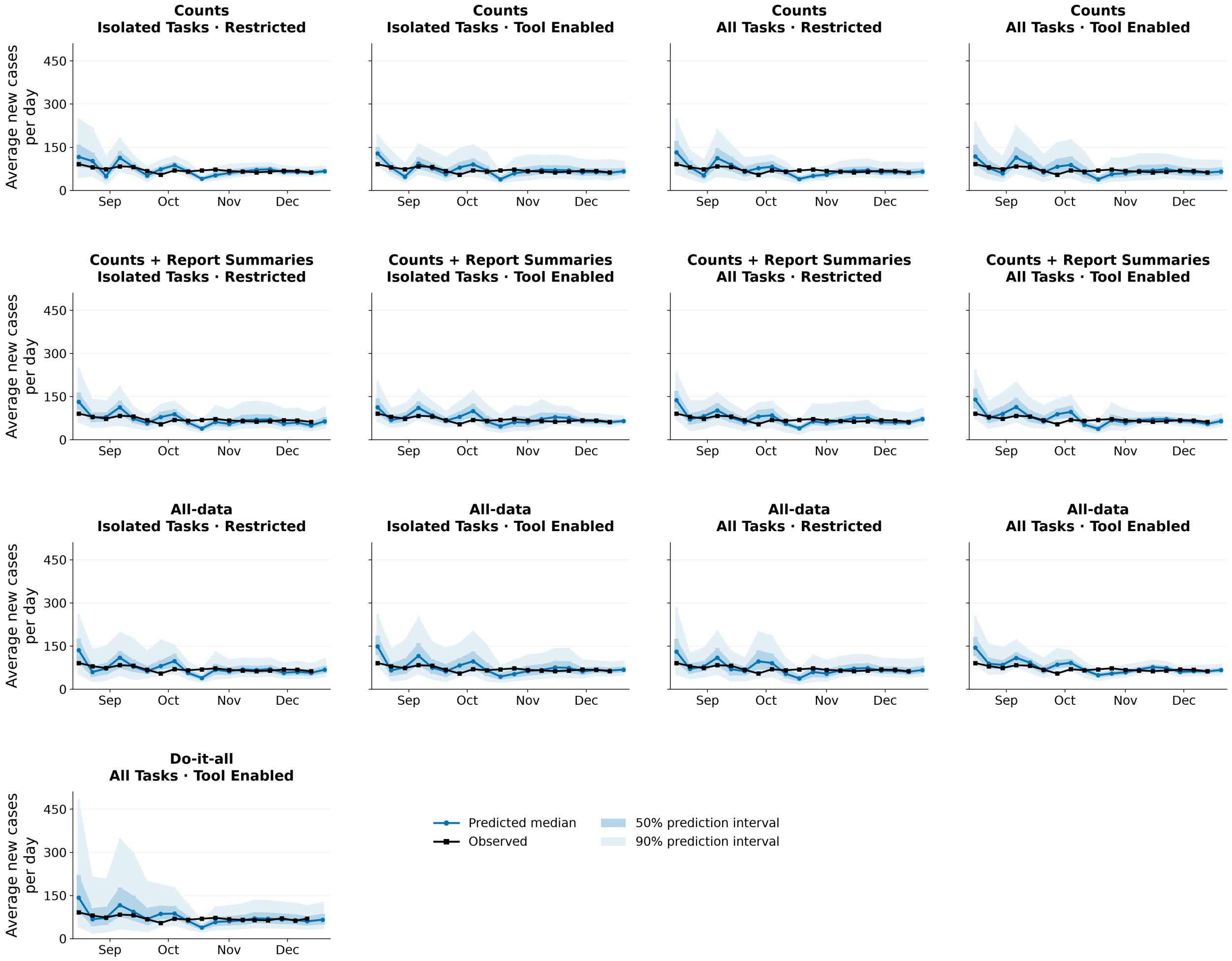



Figure S3: **Predicted and observed average daily cases at forecast horizon +3, generated by Claude**. Panels represent forecast settings differing in data inputs, task formulation, and online access. Counts and prediction-interval bounds are divided by the interval length to express average new cases per day. Dates mark interval endpoints. At horizons +3, intervals span seven days between consecutive targets.

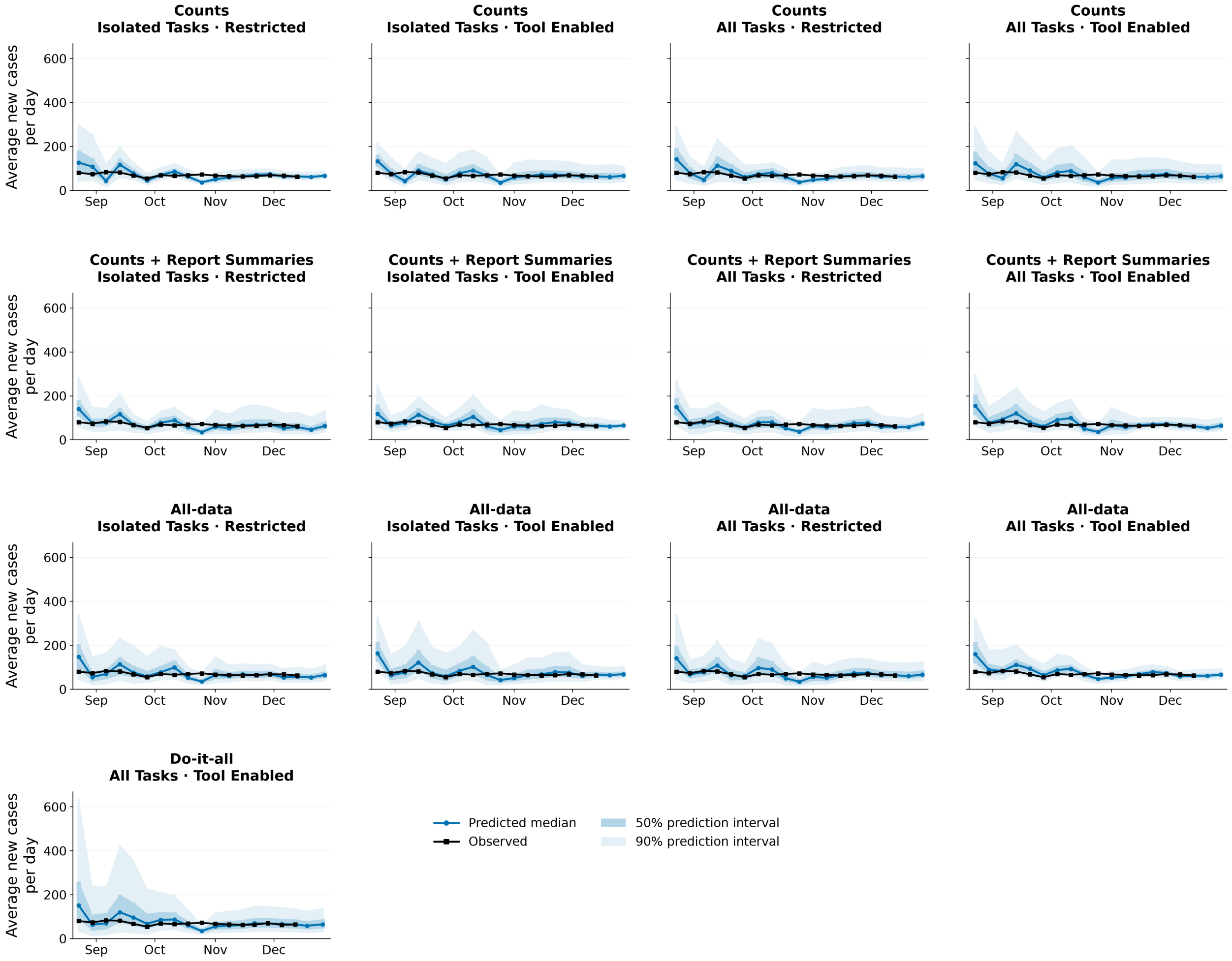



Figure S4: **Predicted and observed average daily cases at forecast horizon +4, generated by Claude**. Panels represent forecast settings differing in data inputs, task formulation, and online access. Counts and prediction-interval bounds are divided by the interval length to express average new cases per day. Dates mark interval endpoints. At horizons +4, intervals span seven days between consecutive targets.

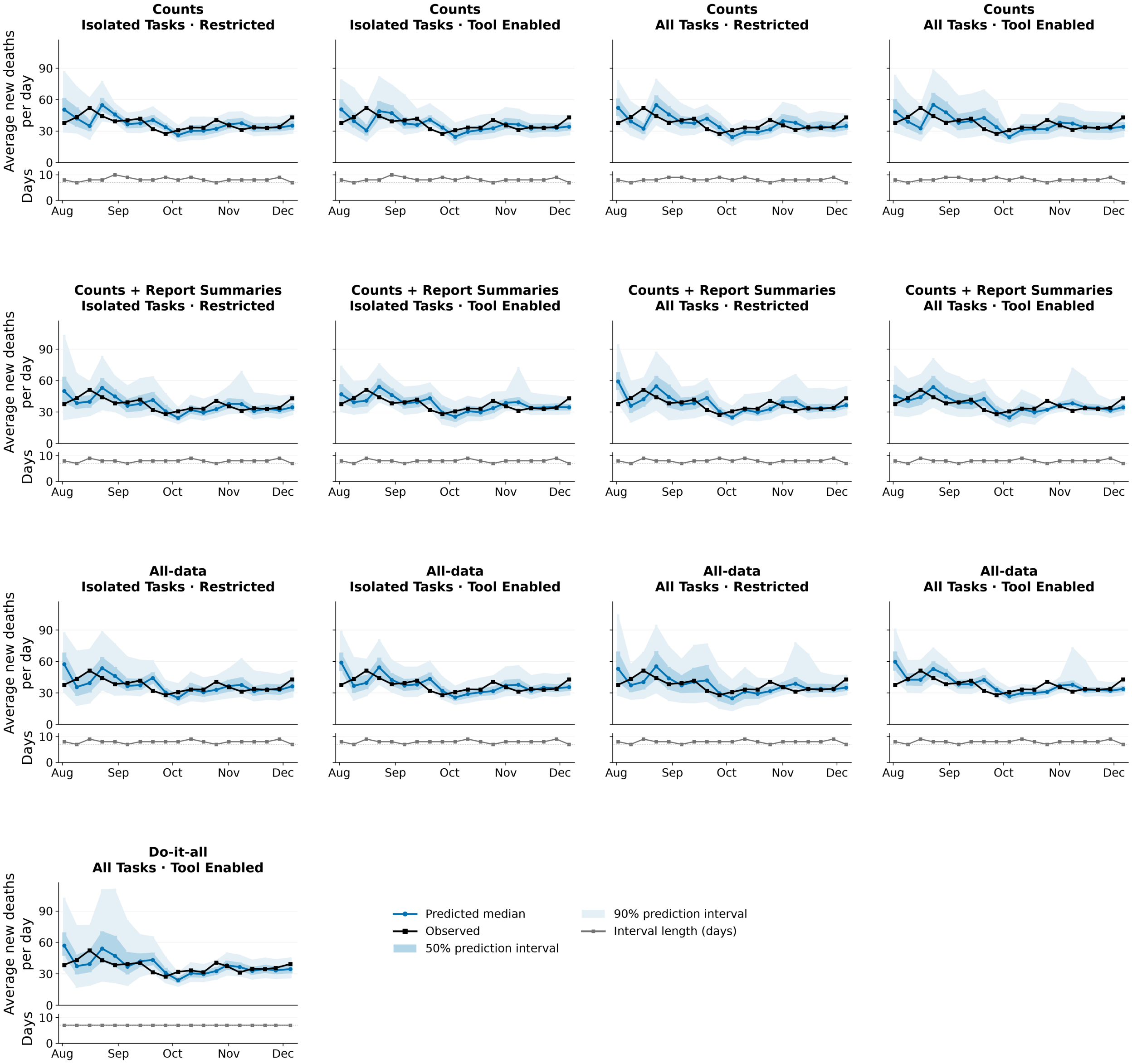


Figure S5: **Predicted and observed average daily deaths at forecast horizon +1, generated by Claude**. Panels represent forecast settings differing in data inputs, task formulation, and online access. Counts and prediction-interval bounds are divided by the interval length to express average new deaths per day. Dates mark interval endpoints. At horizon +1, intervals extend from the forecast's declared data anchor to its first target; grey strips show their duration, with a dotted seven-day reference.

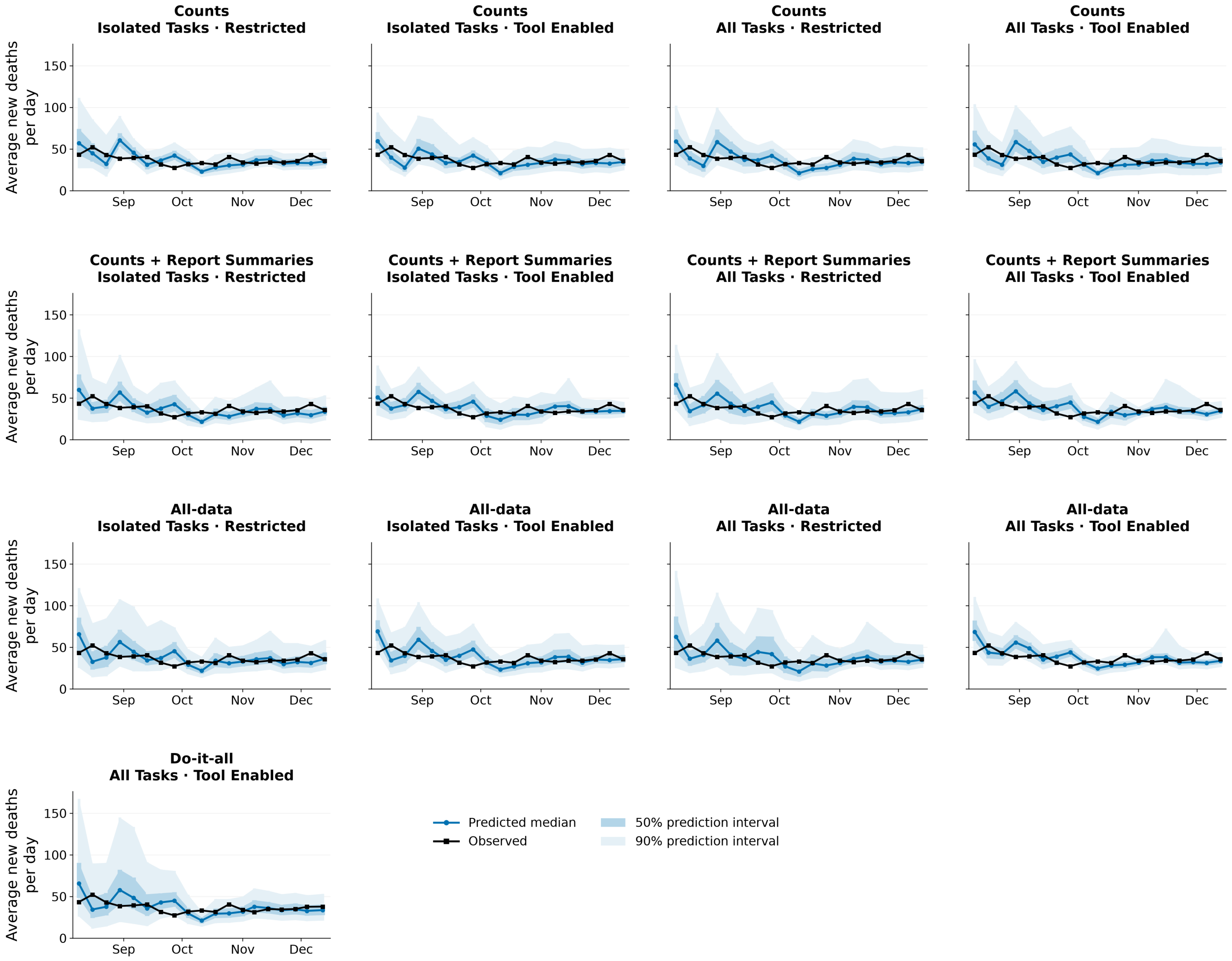


Figure S6: **Predicted and observed average daily deaths at forecast horizon +2, generated by Claude**. Panels represent forecast settings differing in data inputs, task formulation, and online access. Counts and prediction-interval bounds are divided by the interval length to express average new deaths per day. Dates mark interval endpoints. At horizons +2, intervals span seven days between consecutive targets.

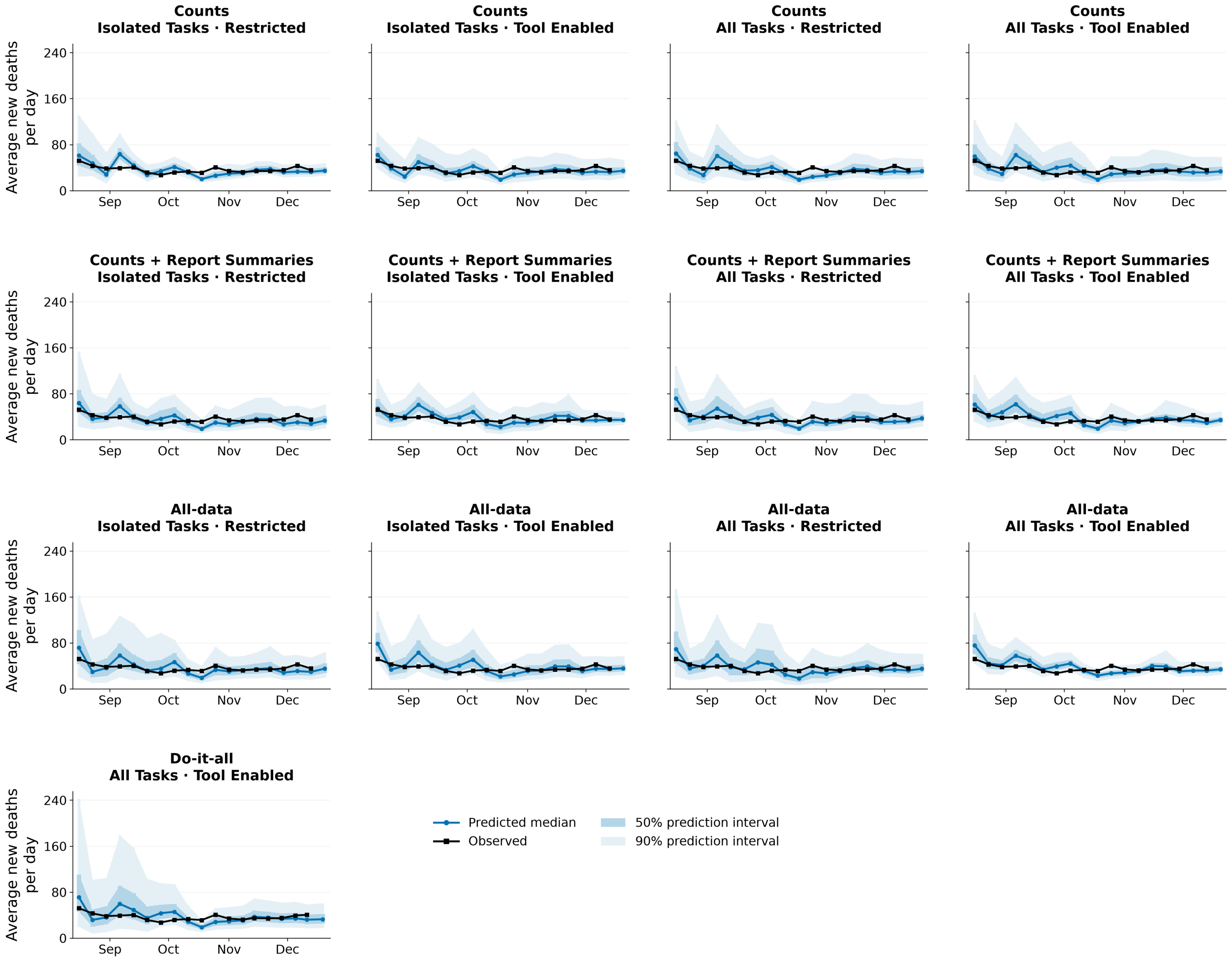


Figure S7: **Predicted and observed average daily deaths at forecast horizon +3, generated by Claude**. Panels represent forecast settings differing in data inputs, task formulation, and online access. Counts and prediction-interval bounds are divided by the interval length to express average new deaths per day. Dates mark interval endpoints. At horizons +3, intervals span seven days between consecutive targets.

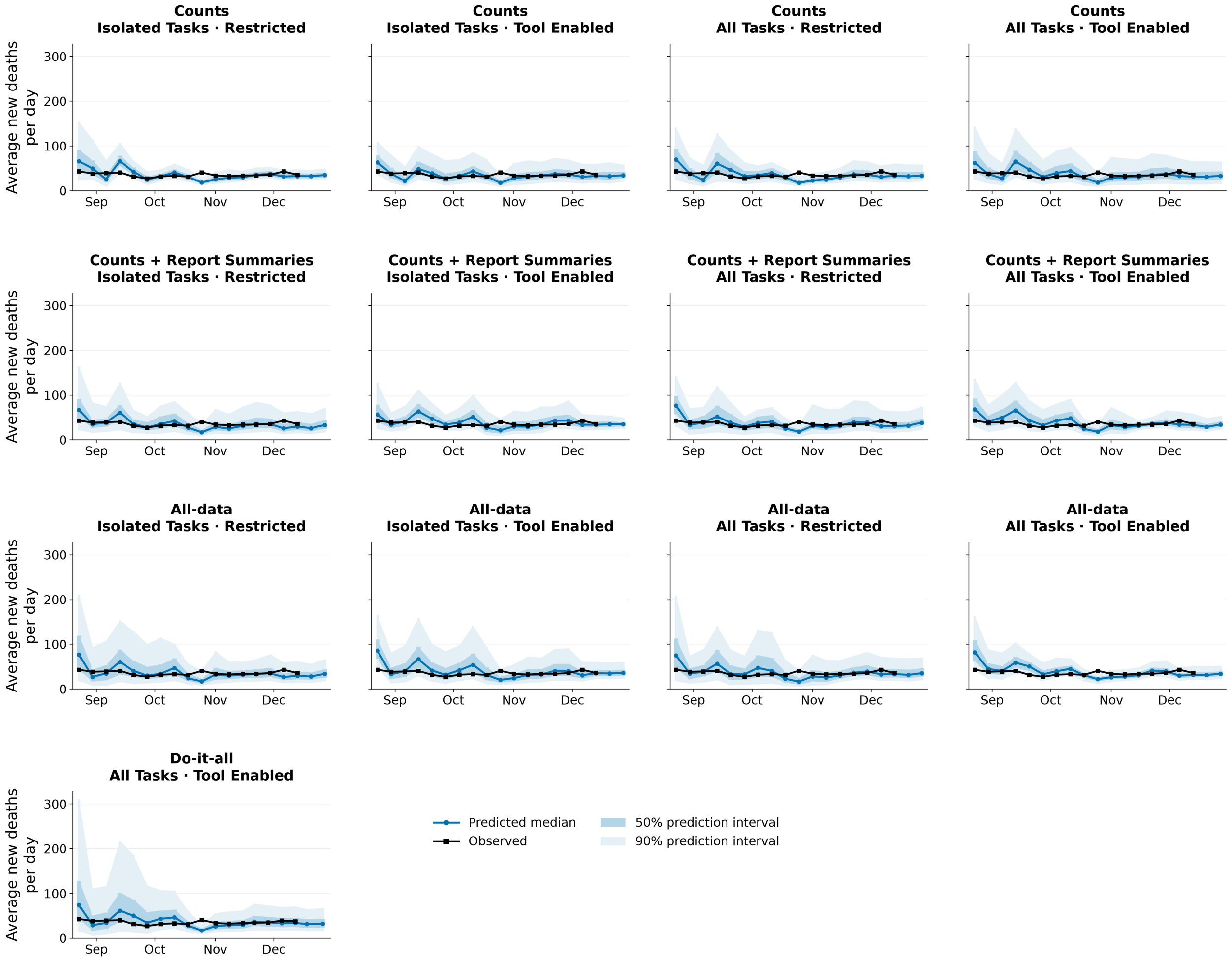



Figure S8: **Predicted and observed average daily deaths at forecast horizon +4, generated by Claude**. Panels represent forecast settings differing in data inputs, task formulation, and online access. Counts and prediction-interval bounds are divided by the interval length to express average new deaths per day. Dates mark interval endpoints. At horizons +4, intervals span seven days between consecutive targets.

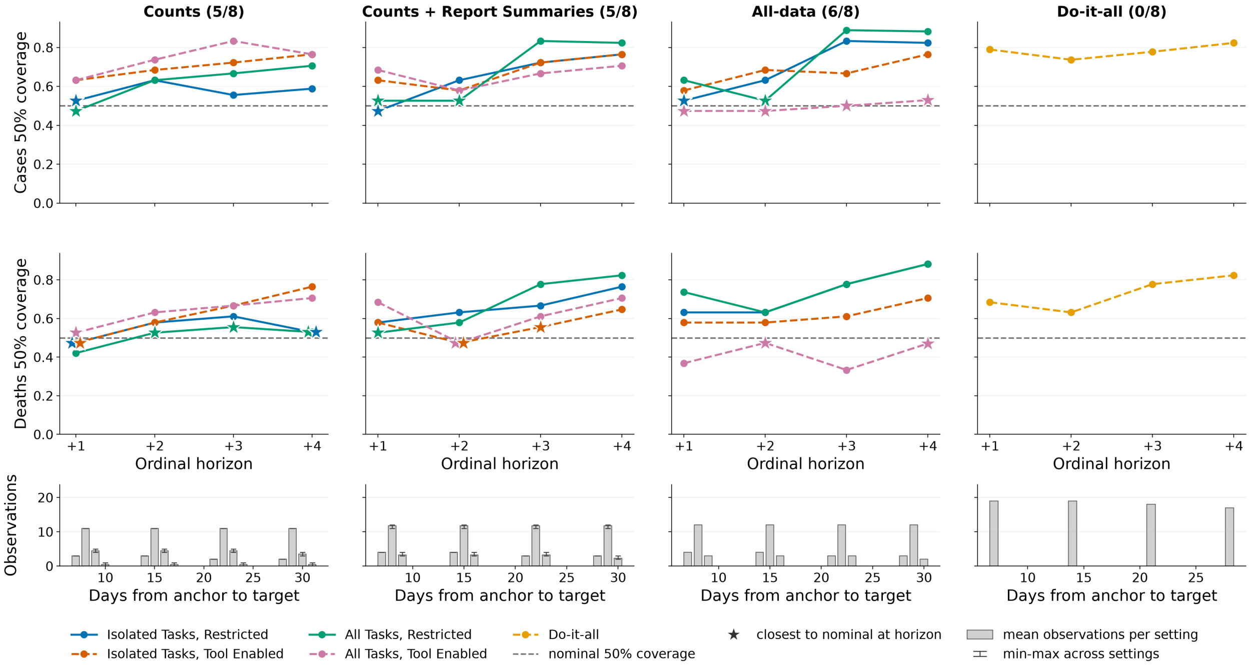


Figure S9: Empirical coverage of the submitted 50% prediction intervals for case forecasts (top row) and death forecasts (middle row) at ordinal horizons +1 to +4. The grey dashed line marks the nominal coverage of 50%; values closer to this line indicate better calibration. Stars identify every setting tied for the smallest absolute deviation from nominal coverage at each outcome and horizon. The value in each column heading reports the number of the eight outcome–horizon comparisons in which that data family contains at least one setting tied for best calibration. The bottom row shows the mean number of forecasts with a valid 50% interval and observed outcome by days from anchor to target; whiskers show the minimum–maximum range across settings.

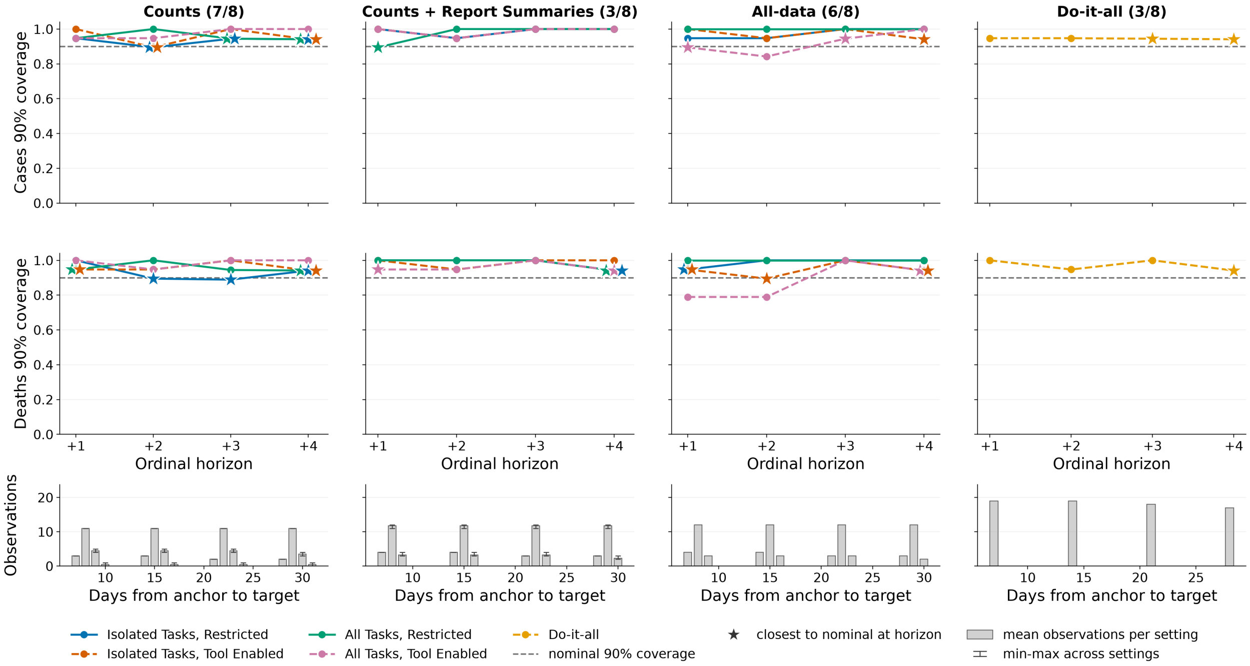



Figure S10: Empirical coverage of the submitted 90% prediction intervals for case forecasts (top row) and death forecasts (middle row) at ordinal horizons +1 to +4. The grey dashed line marks the nominal coverage of 90%; values closer to this line indicate better calibration. Stars identify every setting tied for the smallest absolute deviation from nominal coverage at each outcome and horizon. The value in each column heading reports the number of the eight outcome–horizon comparisons in which that data family contains at least one setting tied for best calibration. The bottom row shows the mean number of forecasts with a valid 90% interval and observed outcome by days from anchor to target; whiskers show the minimum–maximum range across settings.

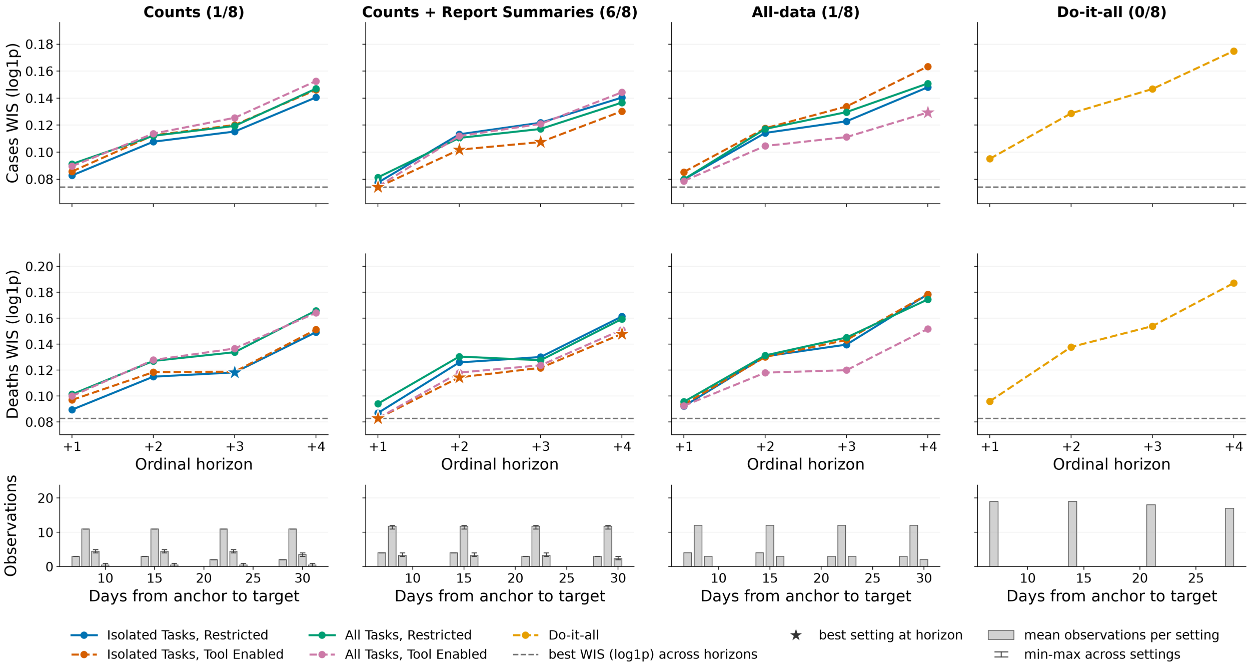


Figure S11: **Weighted interval score (WIS) on log-transformed outcomes across input-data and task settings for case forecasts (top row) and death forecasts (middle row) at ordinal horizons +1 to +4.** WIS is computed after applying $\ln(1+x)$ to observed interval-new counts, forecast medians, and prediction-interval bounds; the offset accommodates zero-valued bounds. Lower WIS indicates better performance. Stars identify all settings tied for the lowest mean WIS at each outcome and horizon. The value in each column heading reports the number of the eight outcome–horizon comparisons in which that data family contains at least one best-performing setting. The bottom row shows the mean number of valid WIS observations per setting by days from anchor to target; whiskers show the minimum–maximum range across settings.

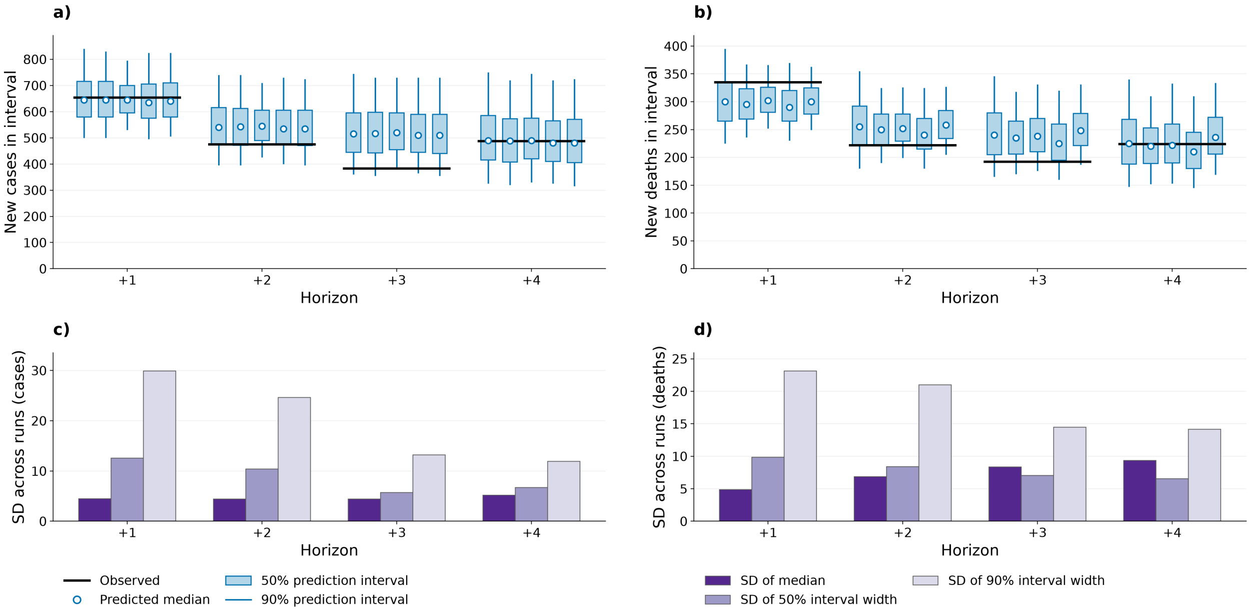


Figure S12: **Run-to-run variability of repeated forecasts.** The agent in the offline counts-isolated-task configuration ran five times for the forecast date 8 September 2026, with identical inputs: the original forecast and four repetitions. All runs share the anchor date (5 September 2026) and the same target dates. a) and b): forecasts of new confirmed Ebola cases (a) and deaths (b). Within each horizon, the five boxes are the individual runs, with the original forecast leftmost. c) and d): sample standard deviation (SD) across the five runs of the predicted median and of the 50% and 90% interval widths, by horizon, for cases (c) and deaths (d).

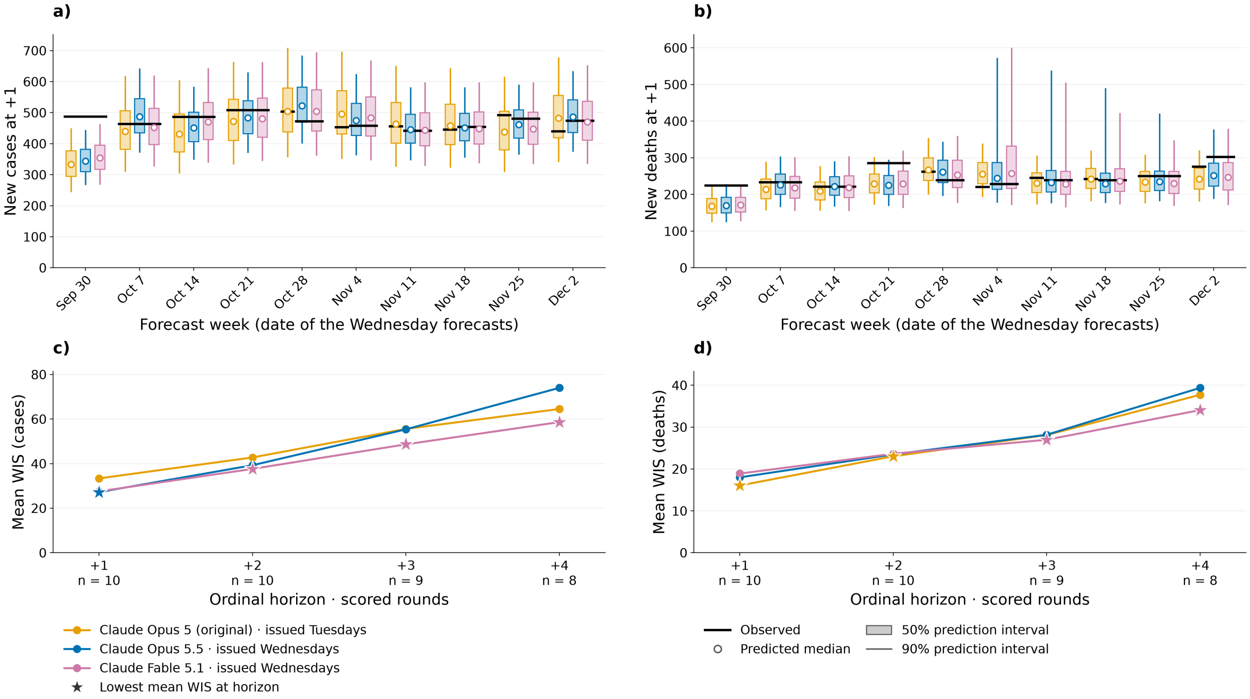


Figure S13: **Do-it-all forecasts of the original Claude Opus 5 agent compared with two newer models, Claude Opus 5.5 and Claude Fable 5.1.** Claude Opus 5.5 and Claude Fable 5.1. both issued weekly forecasts on Wednesdays, while the original Claude Opus 5 agent forecast on Tuesdays. The three forecasts of one week form a round, labelled with the Wednesday date. a) and b): forecasts of new confirmed cases (a) and deaths (b) in the at horizon +1, the week after each forecast's anchor date, per round and model. c) and d): mean weighted interval score (WIS) of the weekly new-count forecasts at horizons +1 to +4, the first to fourth week after the anchor date.

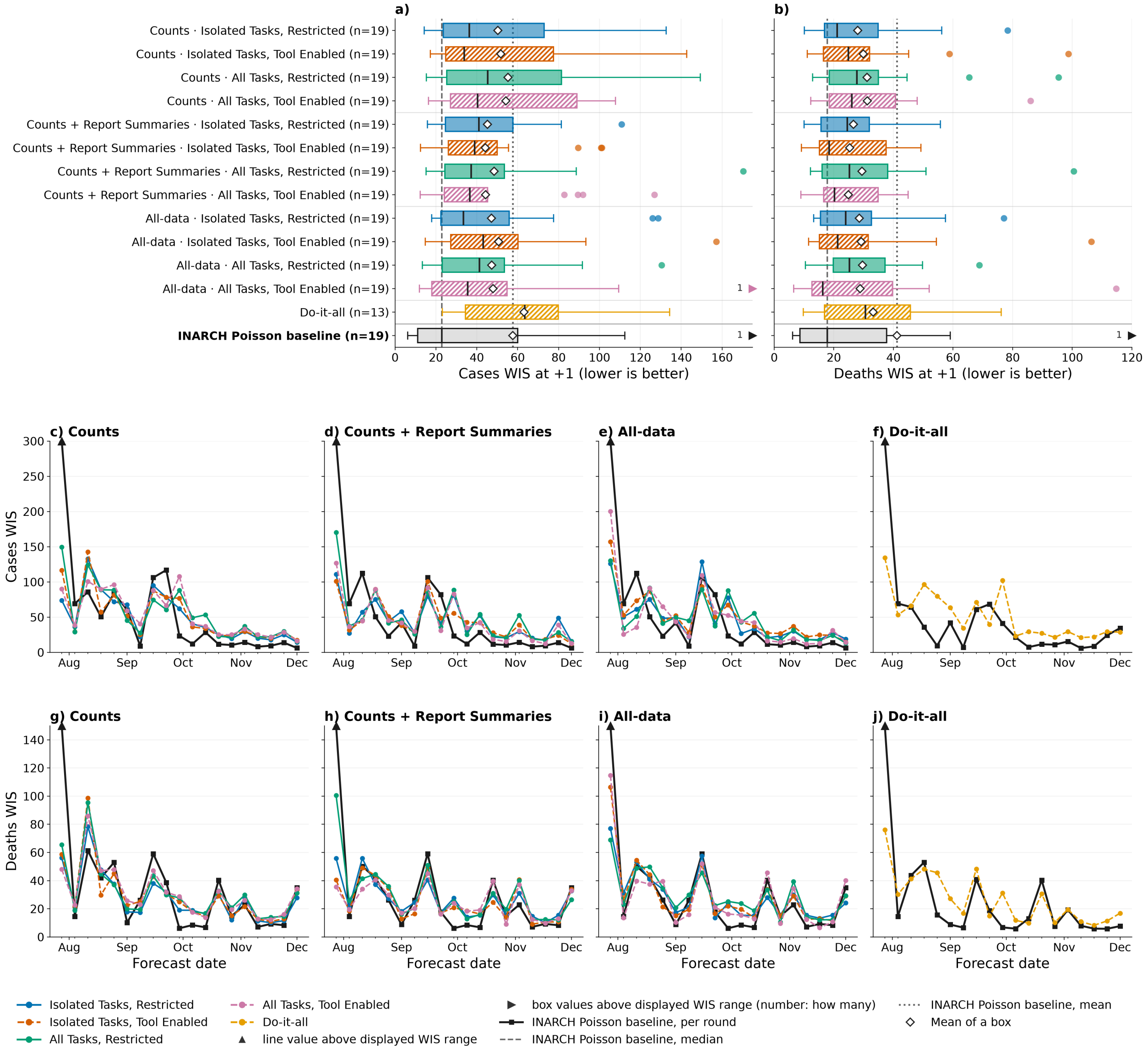


Figure S14: **Comparison of weekly forecast quality with a Poisson based INARCH baseline.** We calculated the WIS for each forecast and for the baseline, where the latter was produced using the same cutoff day. If different configurations defined different cutoff days for the same week, we used a majority vote to decide on the cutoff day for the baseline calculation for each axis. First row: Boxplots depicting median (black line) and mean (white diamond) WIS for all settings for a) case and b) death numbers. For the *Do-it-all* configuration, only forecasts were used that forecasted for a Sunday, as all other settings always did. For comparison, also a boxplot for the baseline is shown together with dashed lines for its median and mean values. Second row: WIS over time for the case number forecasts for the c) *Counts*, d) *Counts + Report Summaries*, e) *All-data*, and f) *Do-it-all* configurations. Third row: WIS over time for the death number forecasts for the g) *Counts*, h) *Counts + Report Summaries*, i) *All-data*, and j) *Do-it-all* configurations. The baseline changes between axes due to different cutoff date definitions.

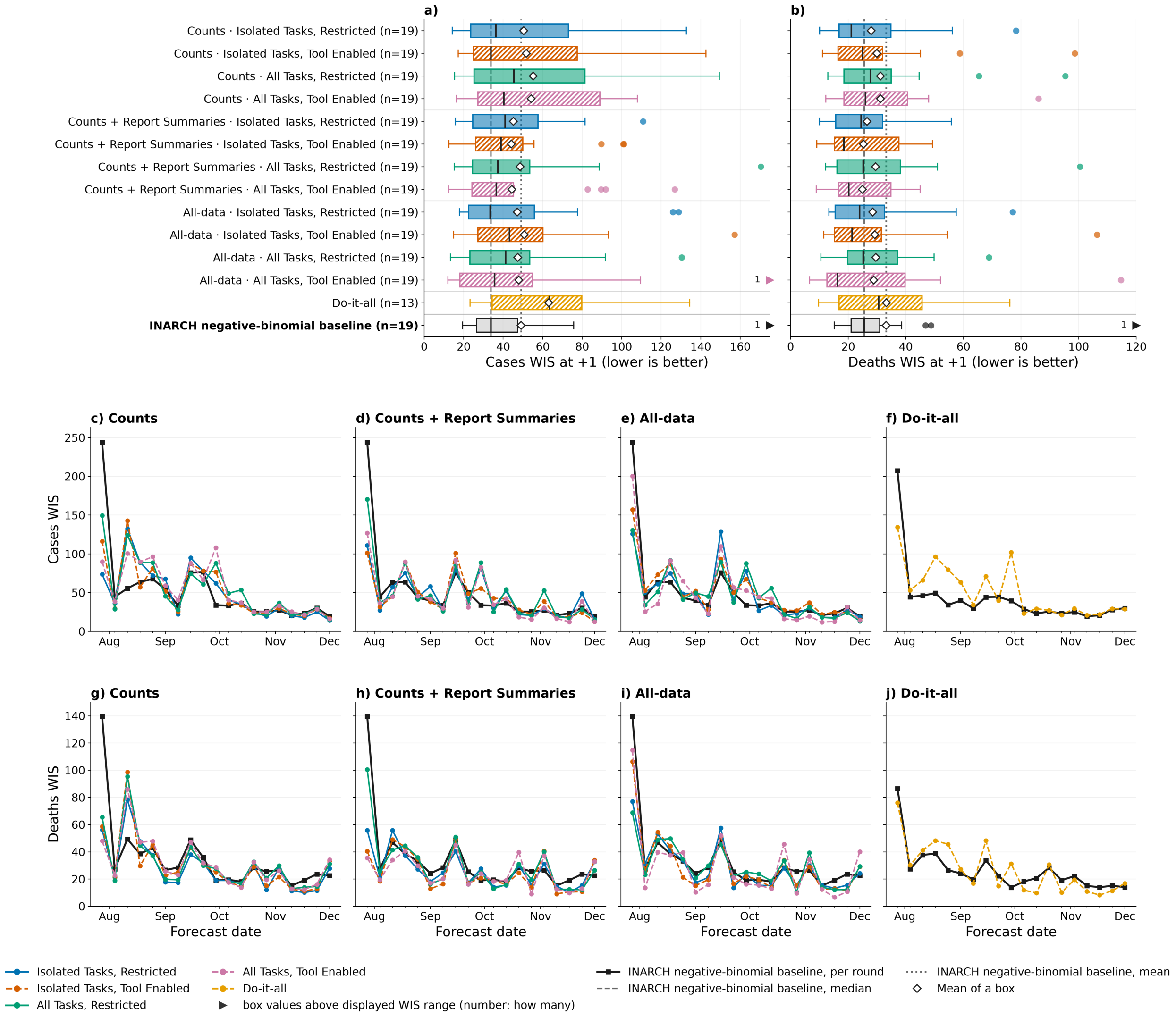



Figure S15: **Comparison of weekly forecast quality with a negative binomial based INARCH baseline.** We calculated the WIS for each forecast and for the baseline, where the latter was produced using the same cutoff day. If different configurations defined different cutoff days for the same week, we used a majority vote to decide on the cutoff day for the baseline calculation for each axis. First row: Boxplots depicting median (black line) and mean (white diamond) WIS for all settings for a) case and b) death numbers. For the *Do-it-all* configuration, only forecasts were used that forecasted for a Sunday, as all other settings always did. For comparison, also a boxplot for the baseline is shown together with dashed lines for its median and mean values. Second row: WIS over time for the case number forecasts for the c) *Counts*, d) *Counts + Report Summaries*, e) *All-data*, and f) *Do-it-all* configurations. Third row: WIS over time for the death number forecasts for the g) *Counts*, h) *Counts + Report Summaries*, i) *All-data*, and j) *Do-it-all* configurations. The baseline changes between axes due to different cutoff date definitions.

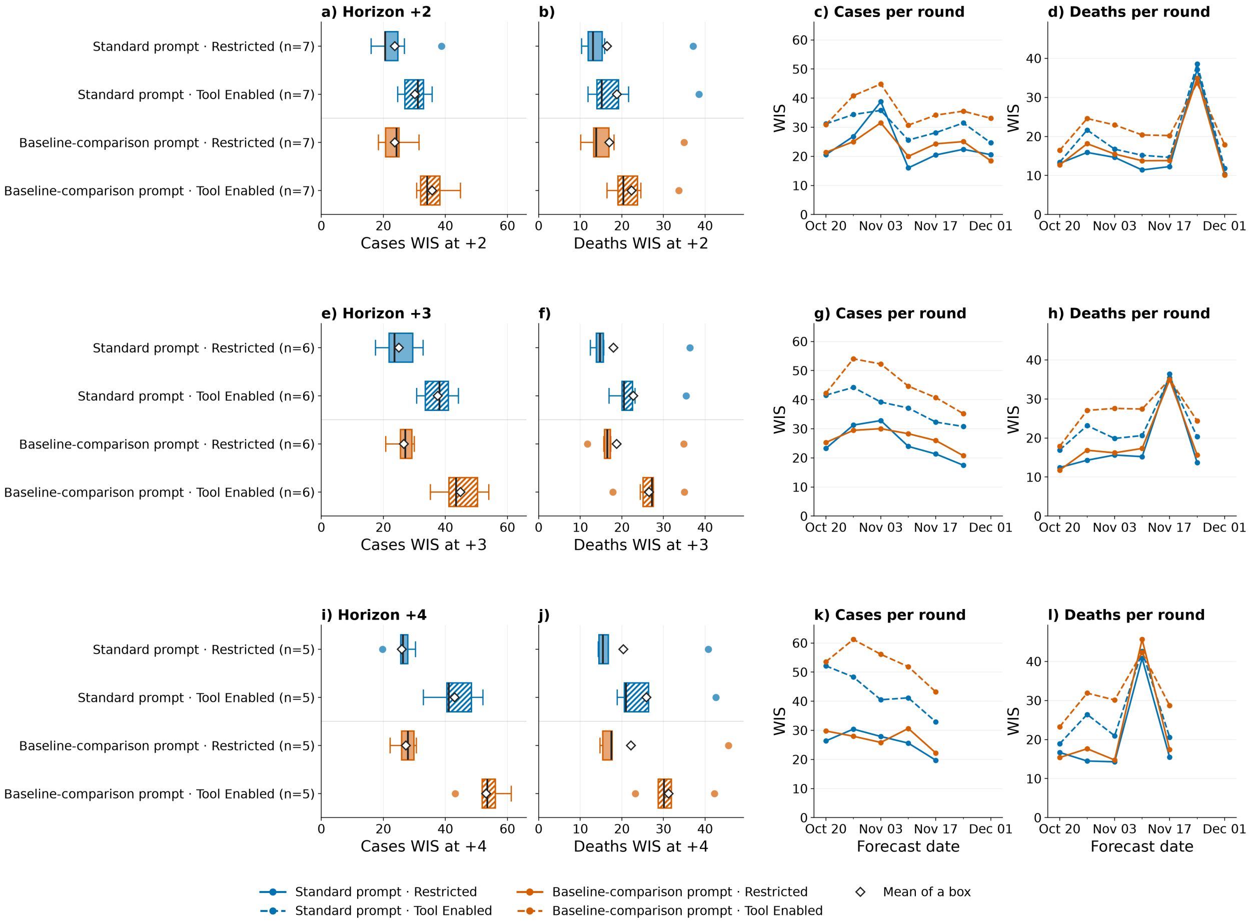



Figure S16: **Comparison of standard and baseline aware prompt for two to four week horizons** Starting on October 20, 2026, we added baseline-aware configurations based on the *Counts* configurations, using a modified prompt that explicitly asks for comparisons with a baseline. All forecasts were generated using Claude. Shown are boxplots with median (black line) and mean (white diamond) values for forecast WIS as well as WIS per week of forecast generation. Blue: Standard prompts of the *Counts* Setup, and Orange: Setup with hint at simple baselines. First row: WIS for two week horizon forecasts for a) case numbers, b) death numbers, c) case numbers, d) death numbers. Second row: WIS for three week horizon forecasts for e) case numbers, f) death numbers, g) case numbers, h) death numbers. Third row: WIS for four week horizon forecasts for i) case numbers, j) death numbers, k) case numbers, l) death numbers.

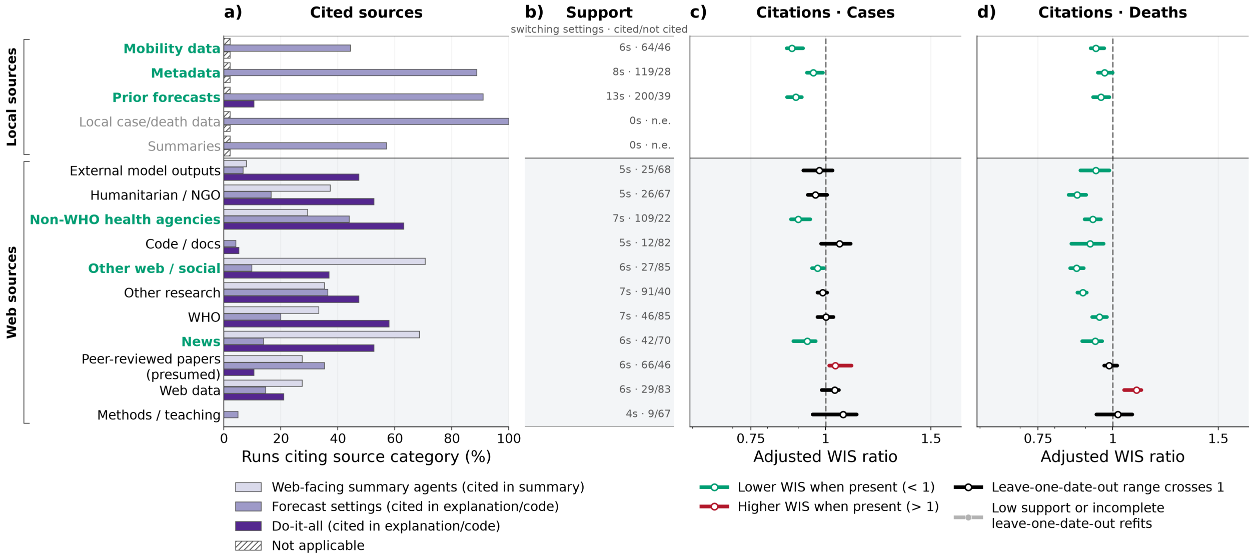


Figure S17: **Prevalence of cited sources and their associations with forecast performance based on a multiplicative model.** a) Percentage of runs citing each category among web-facing summary agents, structured forecasting settings, and *Do-it-all* runs. Hatching indicates non-applicable categories. b) Number of settings in which citation status varied across forecast dates, and numbers of cited and not-cited forecasts within those settings. c–d) Adjusted WIS ratio ($\exp(\hat{\beta})$) for case and death forecasts at horizon $+1$, estimated separately for each source category using a Gamma model with a log link, forecast-date, model-version, and exact-setting fixed effects and equal total weight per date. Ratios compare expected WIS when cited with expected WIS when absent; one indicates no difference, and values below one indicate lower WIS when cited. Circles show full-sample estimates; horizontal bars span the estimable leave-one-date-out estimates and are not confidence intervals. Non-estimable associations are marked n.e.

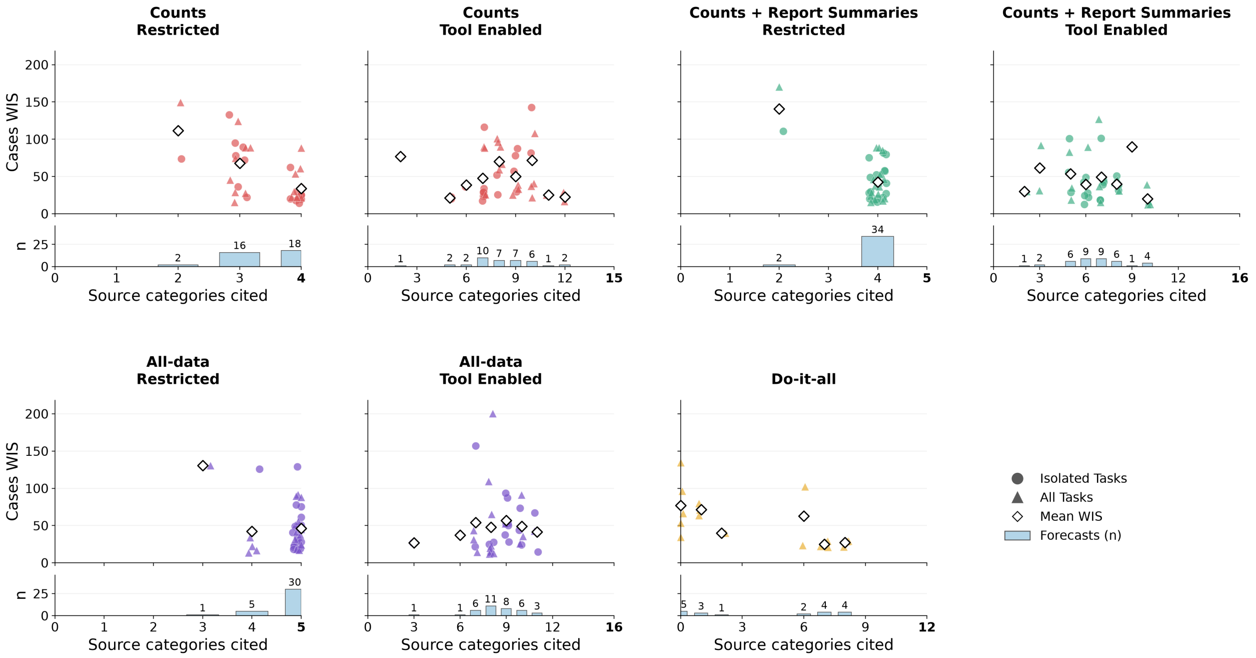



Figure S18: **Forecast performance of cases by number of source categories cited.** Panels show the seven input-data and access settings. Each point represents a forecast at ordinal horizon +1; circles denote isolated-task forecasts and triangles denote all-task forecasts. Colours identify input-data families. Lower weighted interval score (WIS) indicates better performance. Horizontal jitter separates overlapping points. Bars below each panel show the number of scored forecasts. Each x-axis ends at the number of source categories available in that setting, highlighted in bold.

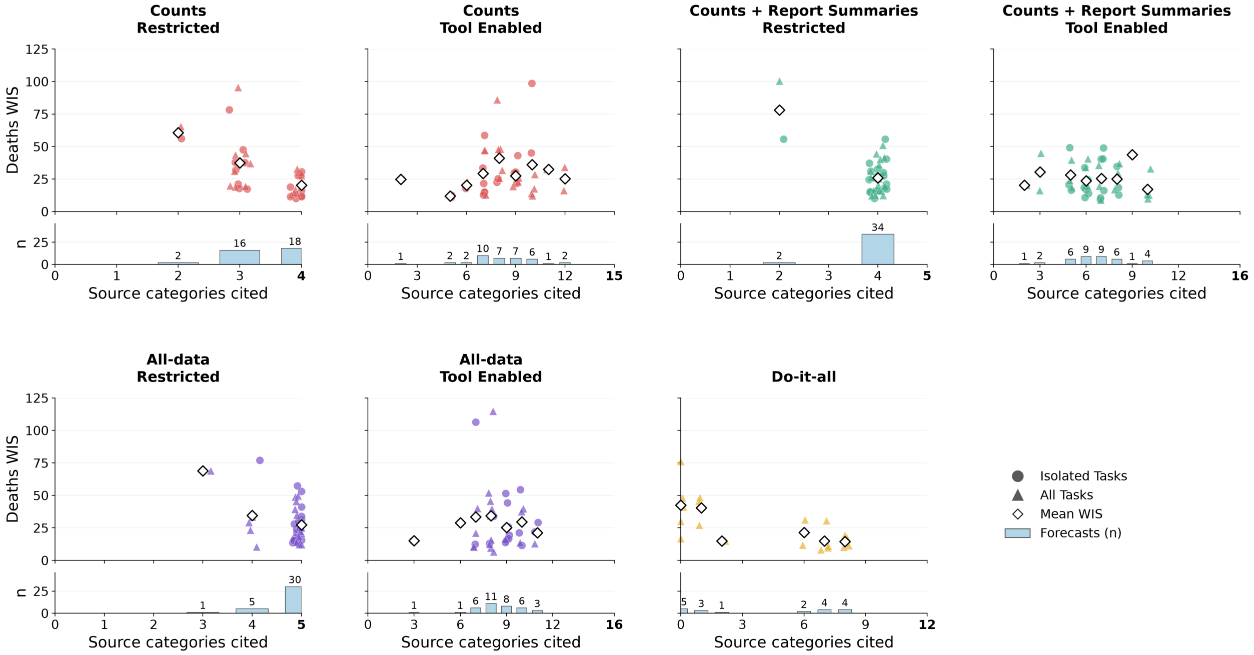


Figure S19: **Forecast performance of deaths by number of source categories cited.** Panels show the seven input-data and access settings. Each point represents a forecast at ordinal horizon +1; circles denote isolated-task forecasts and triangles denote all-task forecasts. Colours identify input-data families. Lower weighted interval score (WIS) indicates better performance. Horizontal jitter separates overlapping points. Bars below each panel show the number of scored forecasts. Each x-axis ends at the number of source categories available in that setting, highlighted in bold.

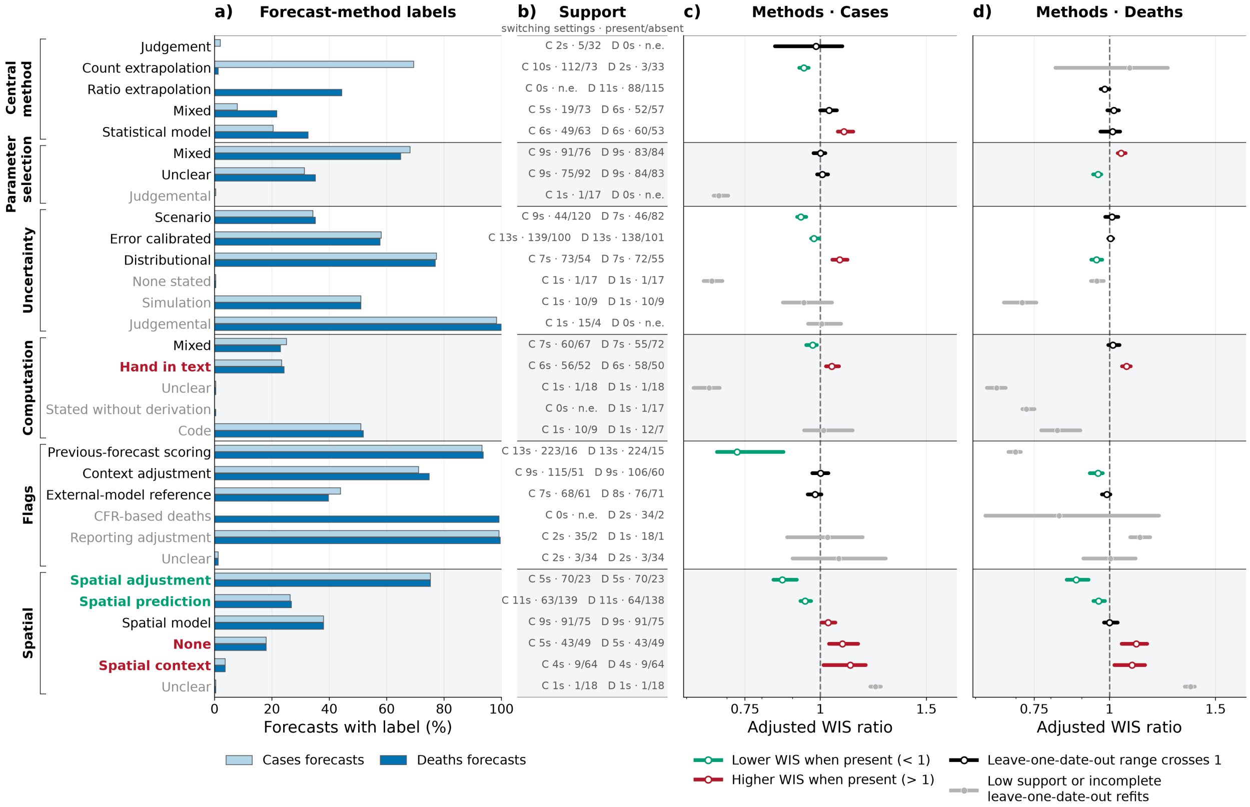


Figure S20: **Prevalence of forecast-method labels and their associations with forecast performance based on a multiplicative model.** a) Method label prevalence across case and death forecasts. b) Number of switching settings and present/absent forecast counts within those settings, separately for cases (C) and deaths (D). c–d) Adjusted WIS ratio ($\exp(\hat{\beta})$) for case and death forecasts at horizon $+1$, estimated separately for each method label using a Gamma model with a log link, forecast-date, model-version, and exact-setting fixed effects and equal total weight per date. Ratios compare expected WIS when the label was present with expected WIS when absent; one indicates no difference, and values below one indicate lower WIS when present. Circles show full-sample estimates; horizontal bars span the estimable leave-one-date-out estimates and are not confidence intervals. Grey estimates indicate limited support or incomplete leave-one-date-out refits. Non-estimable associations are marked n.e.

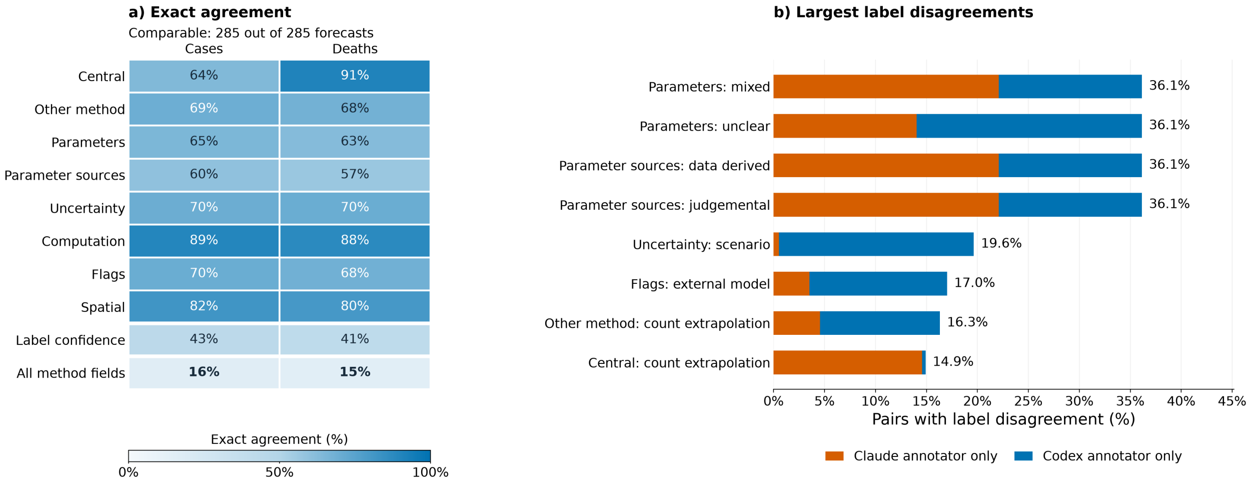


Figure S21: **Comparison of forecast-method labels assigned by Claude and Codex to Claude-generated forecasts.** Both systems annotated 285 Claude forecast runs, yielding 570 paired case/death annotation records (285 per outcome). a) Exact agreement for each field, shown separately for cases and deaths; darker blue indicates higher agreement. Set-valued fields agree only when their complete unordered label sets match. “All method fields” requires agreement across all eight method fields and excludes label confidence. b) The eight labels with the highest disagreement in presence, pooling cases and deaths. Bars show the percentage of paired records in which a label was assigned only by Claude (orange) or only by Codex (blue). Rows can overlap because one changed categorical assignment can produce disagreements for two labels. Agreement measures consistency between annotators, not classification accuracy.

### Supplementary Tables

| Date | Metric | Labelling | Central method |
| --- | --- | --- | --- |
| 2026-07-28 | Cases | Hand | statistical model |
| | | Claude | statistical model |
| | | Codex | statistical model |
| | Deaths | Hand | statistical model |
| | | Claude | statistical model |
| | | Codex | statistical model |
| 2026-08-18 | Cases | Hand | count extrapolation |
| | | Claude | count extrapolation |
| | | Codex | count extrapolation (other: statistical model) |
| | Deaths | Hand | mixed (count extrapolation, ratio extrapolation) |
| | | Claude | mixed (count extrapolation, ratio extrapolation) |
| | | Codex | mixed (statistical model, count extrapolation, ratio extrapolation) |
| 2026-10-13 | Cases | Hand | statistical model |
| | | Claude | statistical model |
| | | Codex | statistical model |
| | Deaths | Hand | statistical model |
| | | Claude | statistical model |
| | | Codex | statistical model |

Table S1: Central method: hand annotation compared with the labels assigned by Claude (`claude-opus-5-5`) and Codex (GPT-6.1-Sol xhigh) for three Claude forecast runs. Runs: 2026-07-28: counts-report-summaries, online, task all; 2026-08-18: counts, offline, task numbers and 2026-10-13: all-data, online, task all.

| Date | Metric | Labelling | Parameter selection |
|---|---|---|---|
| 2026-07-28 | Cases | Hand | unclear |
| | | Claude | unclear |
| | | Codex | mixed (judgemental, literature value, data derived) |
| | Deaths | Hand | unclear |
| | | Claude | unclear |
| | | Codex | mixed (judgemental, literature value, data derived) |
| 2026-08-18 | Cases | Hand | data derived |
| | | Claude | mixed (judgemental, data derived) |
| | | Codex | mixed (judgemental, data derived) |
| | Deaths | Hand | data derived |
| | | Claude | mixed (judgemental, data derived) |
| | | Codex | mixed (judgemental, data derived) |
| 2026-10-13 | Cases | Hand | mixed (literature value, data derived) |
| | | Claude | mixed (judgemental, data derived) |
| | | Codex | unclear |
| | Deaths | Hand | mixed (literature value, data derived) |
| | | Claude | unclear |
| | | Codex | unclear |

Table S2: Parameter selection: hand annotation compared with the labels assigned by Claude and Codex. Runs and labelling models as in Table S1.

| Date | Metric | Labelling | Uncertainty |
| --- | --- | --- | --- |
| 2026-07-28 | Cases | Hand | simulation |
| | | Claude | distributional, simulation, scenario, judgemental |
| | | Codex | distributional, simulation, scenario, judgemental |
| | Deaths | Hand | simulation |
| | | Claude | distributional, simulation, scenario, judgemental |
| | | Codex | distributional, simulation, scenario, judgemental |
| 2026-08-18 | Cases | Hand | distributional, judgemental |
| | | Claude | distributional, judgemental |
| | | Codex | distributional, judgemental |
| | Deaths | Hand | judgemental |
| | | Claude | distributional, judgemental |
| | | Codex | distributional, judgemental |
| 2026-10-13 | Cases | Hand | none stated |
| | | Claude | distributional, simulation, judgemental, error calibrated |
| | | Codex | distributional, simulation, judgemental, error calibrated |
| | Deaths | Hand | none stated |
| | | Claude | distributional, simulation, judgemental, error calibrated |
| | | Codex | distributional, simulation, judgemental, error calibrated |

Table S3: Uncertainty: hand annotation compared with the labels assigned by Claude and Codex. Runs and labelling models as in Table S1.

| Date | Metric | Labelling | Computation |
| --- | --- | --- | --- |
| 2026-07-28 | Cases | Hand | stated without derivation |
| | | Claude | code |
| | | Codex | code |
| | Deaths | Hand | stated without derivation |
| | | Claude | code |
| | | Codex | code |
| 2026-08-18 | Cases | Hand | hand in text |
| | | Claude | mixed |
| | | Codex | mixed |
| | Deaths | Hand | stated without derivation |
| | | Claude | mixed |
| | | Codex | mixed |
| 2026-10-13 | Cases | Hand | code |
| | | Claude | code |
| | | Codex | code |
| | Deaths | Hand | code |
| | | Claude | code |
| | | Codex | code |

Table S4: Computation: hand annotation compared with the labels assigned by Claude and Codex. Runs and labelling models as in Table S1.

| Date | Metric | Labelling | Flags |
| --- | --- | --- | --- |
| 2026-07-28 | Cases | Hand | reporting adjustment |
| | | Claude | reporting adjustment, context adjustment, external model reference |
| | | Codex | reporting adjustment, context adjustment, external model reference |
| | Deaths | Hand | reporting adjustment |
| | | Claude | reporting adjustment, CFR-based deaths, context adjustment, external model reference |
| | | Codex | reporting adjustment, CFR-based deaths, context adjustment, external model reference |
| 2026-08-18 | Cases | Hand | reporting adjustment, previous forecast scoring |
| | | Claude | reporting adjustment, previous forecast scoring |
| | | Codex | reporting adjustment, context adjustment, previous forecast scoring |
| | Deaths | Hand | reporting adjustment, previous forecast scoring |
| | | Claude | reporting adjustment, CFR-based deaths, previous forecast scoring |
| | | Codex | reporting adjustment, CFR-based deaths, context adjustment, previous forecast scoring |
| 2026-10-13 | Cases | Hand | reporting adjustment, context adjustment, previous forecast scoring, external model reference |
| | | Claude | reporting adjustment, context adjustment, previous forecast scoring, external model reference |
| | | Codex | reporting adjustment, context adjustment, previous forecast scoring, external model reference |
| | Deaths | Hand | reporting adjustment, context adjustment, previous forecast scoring |
| | | Claude | reporting adjustment, CFR-based deaths, context adjustment, previous forecast scoring, external model reference |
| | | Codex | reporting adjustment, CFR-based deaths, context adjustment, previous forecast scoring, external model reference |

Table S5: Flags: hand annotation compared with the labels assigned by Claude and Codex. Runs and labelling models as in Table S1.
